# Distinct profiles of ghrelin dysregulation in a cross-sectional study of Parkinson’s disease, Lewy body dementias, and Alzheimer’s disease

**DOI:** 10.64898/2026.12.15.26370151

**Authors:** Karl Austin-Muttitt, Bethan R. David, Martina Sassi, Ellen Lirani-Silva, Lauren Bailey, Jessica Stoneman, Biju Mohamed, Ffion Thomas, Paul C. Donaghy, Alison J. Yarnall, Alwena H. Morgan, Jeffrey S. Davies

## Abstract

The development of blood-based biomarkers of age-related neurodegenerative diseases has the potential to rapidly enhance our understanding of disease mechanisms and the development of new therapies where there is significant unmet need. However, readily accessible circulating biomarkers that distinguish neurodegenerative disease states are currently lacking. In this study, we conducted a multi-site clinical trial to determine whether circulating profiles of both the acylated and unacylated isoforms of the stomach hormone, ghrelin, across a baseline fasting timepoint and three post-prandial timepoints (5, 60 and 180 minute) could distinguish Parkinson’s disease (PD) from Parkinson’s disease dementia (PDD) (primary aim), and whether it distinguishes between similar but distinct dementias, including dementia with Lewy bodies (DLB) and Alzheimer’s disease (AD) (secondary aim) (ClinicalTrials.gov ID: NCT05381090). 84 participants completed the trial and following quality control, 78 were analysed (17 in PD, 10 in PDD, 17 in DLB, 14 in AD, and 20 in control groups). We report that the acylated to unacylated ghrelin (AG:UAG) ratio was reduced in PDD compared to PD and was linked to cognitive impairment. This finding was validated via pooled analysis with an independent cohort (total 36 in PD, 18 in PDD). Notably, AG:UAG distinguished PDD from DLB and AD; a classification model trained on AG and UAG was 76% accurate in separating PDD from DLB. In summary, circulating ghrelin profiles could help identify individuals at-risk of cognitive decline and stratify PD, PDD and DLB for clinical trials. Excitingly, we suggest the possibility of disease modifying therapies targeting the ghrelin system to slow or prevent cognitive decline in Lewy body disease.

## Introduction

Age-related dementias are increasingly common and are predicted to lead to a significant increase in the global socio-economic burden. While effective treatments are lacking for the majority of dementia types, recent advances suggest that disease-modifying approaches are possible (van Dyck et al., 2023). To facilitate development of effective therapies there is urgent need to better understand dementia sub-types for clinical trial recruitment. This objective has been facilitated by the development of blood-based biomarkers associated with dementias, including plasma p-tau217 which can accurately identify the presence of Alzheimer’s disease (AD) pathology (Palmqvist et al., 2020). The discovery of novel plasma profiles of neuroendocrine factors to characterise dementias would hold promise for stratifying similar, but distinct, neurodegenerative disease subtypes by identifying underlying differences in pathological mechanisms. Identified dysfunction of neurohormonal systems may reveal targets for therapeutic intervention.

With this in mind, we have studied the stomach-derived circulating hormone, ghrelin, in the context of neurodegeneration and cognition in rodents and humans. Ghrelin is produced and secreted from enteroendocrine cells in the gastric fundus during periods of energy restriction. The mature form of the peptide is 28 amino acids in length and circulates in acylated (AG) and unacylated (UAG) isoforms. The post-translational acylation event, often referred to as octanoylation due to the addition of an 8-carbon octanoic acid, is mediated by ghrelin-O-acyltransferase (GOAT) and allows for affinity to the growth-hormone secretagogue receptor type-1a (GHS-R1a), often referred to as the ghrelin receptor. AG mediates orexigenic, neuroprotective, anti-inflammatory signalling as well as improvements in cognition; UAG lacks the ability to stimulate GHS-R1a activation and can have distinct or opposing biological effects.

Notably, preclinical studies have demonstrated that AG has beneficial effects on adult hippocampal neurogenesis (AHN) and spatial memory performance, whilst UAG, also referred to as des-acyl-ghrelin, is associated with reduced AHN and impaired memory performance. A recent meta-analysis suggests a link between reduced circulating ghrelin levels and PD (Gouveia et al., 2025). Indeed, our prior clinical study reported reduced levels of circulating AG:UAG in people with Parkinson’s disease dementia (PDD) compared to PD and healthy controls when quantified across a fasting-refeeding time period. Moreover, expression of the ghrelin acylating enzyme, ghrelin-O-acyl transferase (GOAT), was reduced in the PDD hippocampus suggesting a reduction in the ability to acylate the peptide locally and implicating dysregulated ghrelin acylation in PDD pathology (Hornsby et al., 2020). Circulating AG is also altered in AD (Yoshino et al., 2018), suggesting the ghrelin system is dysfunctional in a variety of dementias.

Here, we tested whether previous results demonstrating reduced AG:UAG ratio in PDD compared to PD could be reproduced in a distinct patient cohort using a multi-centre trial design. We also evaluated whether AG:UAG was altered in other dementia types, DLB and AD. We report that the AG:UAG ratio was reduced in PDD compared to PD and was linked to cognitive impairment, providing important validation of earlier findings (Hornsby et al., 2020). Notably, AG:UAG distinguished PDD from DLB and AD; a machine learning classification model trained only on AG and UAG was 76% accurate in separating PDD from DLB and identified a subset of “PDD-like” PD participants. Moreover, we also report that the circulating ratio of AG to the endogenous GHSR inverse agonist, LEAP2 (AG:LEAP2), was reduced in PDD. This provides important additional biological rationale supporting a mechanistic role for the ghrelin-axis in PDD.

In summary, circulating ghrelin profiles could help identify individuals at risk of cognitive decline and stratify underlying ghrelin system dysfunction across neurodegenerative diseases in clinical trials. Our data suggest the possibility of disease modifying therapies targeting the ghrelin system to slow or prevent cognitive decline in Lewy body disease.

## Results

90 participants were recruited to the trial, of which 87 were confirmed to be eligible, and 84 completed the trial (Fig. 1a,b). The characteristics of the participants and sites are summarised in Table 1a–b. In some analyses, we pooled data with our prior study (Hornsby et al., 2020) for a total of 139 included participants (Suppl. Table 1a).

**Figure 1:**
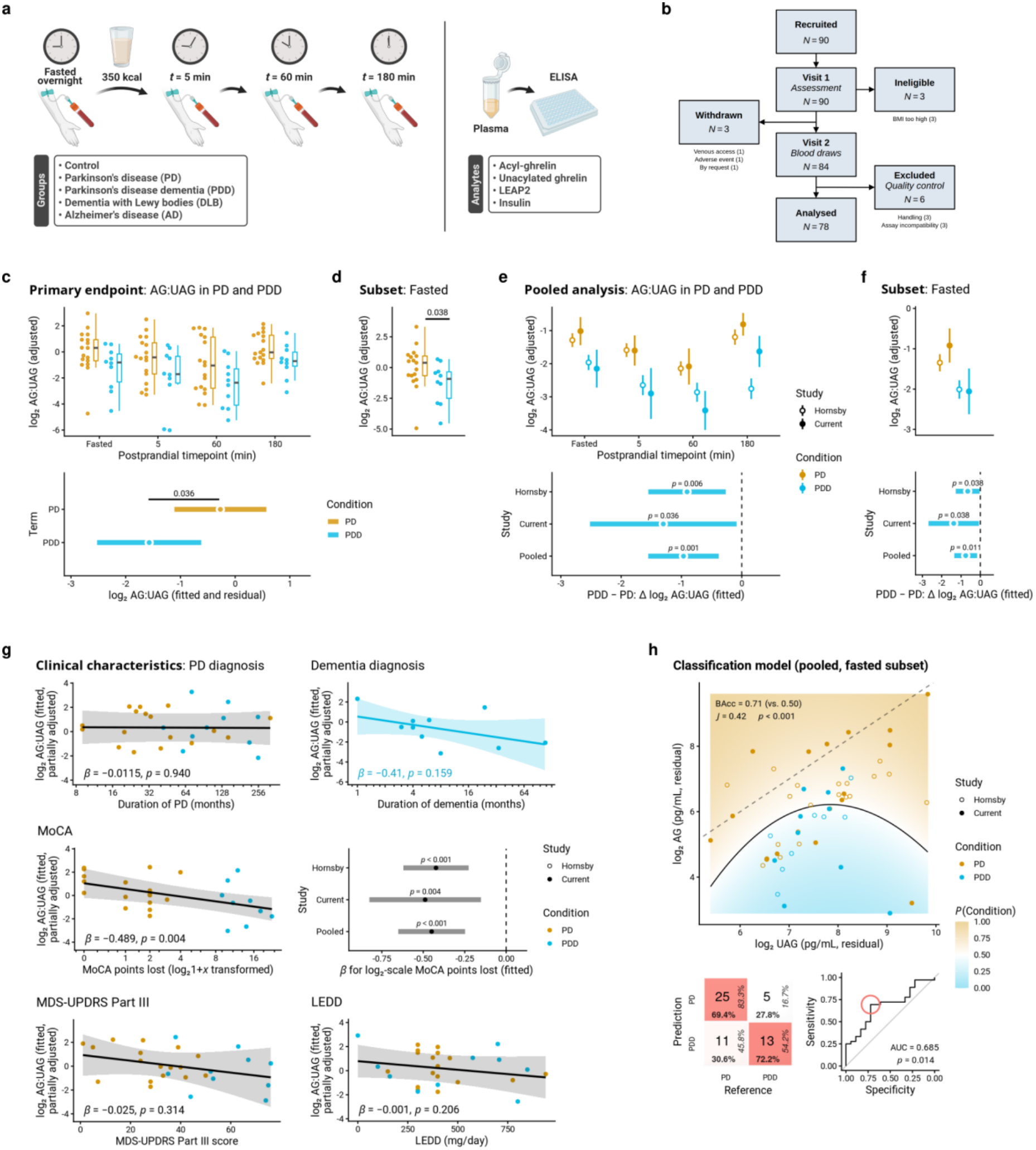
AG:UAG predicts cognition and dementia status in PD and PDD. **a**, Experimental schematic. Blood draws following an overnight fast, and at the 5, 60, and 180 min timepoints following feeding, are assayed via ELISA to measure circulating plasma AG, UAG, LEAP2 and insulin. **b**, A total of 90 participants were recruited, of which 84 completed the trial visits. For the primary endpoint, following quality control, measurements for 78 participants were able to be analysed. **c**, Comparison of plasma AG:UAG between PD (*n* = 17) and PDD (*n* = 10) at prandial timepoints. *Upper:* Distribution of measured AG:UAG values adjusted for age, sex, and BMI shown via scatter and box plot. *Lower:* Comparison of the mean and 95% CIs for each group show separation, with PDD participants having lower AG:UAG ratio (*p* = 0.036 via contrast of PD and PDD fitted terms). **d**, Subset analysis of AG:UAG at the baseline fasting timepoint only. PDD participants have a lower fasting AG:UAG (*p* = 0.038). **e**, Analysis including results from our prior study on an independent cohort (total *n* = 36 PD, 18 PDD; prior study labelled Hornsby). *Upper:* Distribution of AG:UAG shown via mean and SE lines, separated by study (Hornsby: open; Current: closed). *Lower:* Forest plot showing the mean and 95% CIs for the contrast between PD and PDD fitted terms in each study. Aggregate evidence supports a decrease in PDD (*p* = 0.001). **f**, Subset analysis of pooled AG:UAG data at the baseline fasting timepoint only, showing aggregate support for a decrease in PDD (*p* = 0.011). **g**, Partial residual plots showing associations between adjusted AG:UAG and clinical characteristics. We highlight evidence for an association between AG:UAG and cognitive performance (MoCA points lost; *p* = 0.004). *Middle right:* A forest plot summarising aggregated evidence across studies for this association (*p* < 0.001). **h**, A classification model trained on pooled fasting data separates PDD from PD participants based on adjusted AG and UAG measurements. The shape of the decision boundary (black line) suggests PDD participants form a cluster with reduced AG:UAG and total ghrelin. Balanced accuracy is 71% (chance is 50%; p < 0.001 via one-sided Wald *z*-test). *Bottom left:* Confusion matrix for the classifier, showing class recalls (69% PD, 72% PDD). *Bottom right:* ROC curve for the classifier, showing moderate performance (AUC = 0.685; *p* = 0.014 via one-sided Mann-Whitney *U* test). The optimal threshold is indicated (red: *Sp* = 0.722, *Sn* = 0.694). Based on this model of fasting AG and UAG data, a subpopulation of 11 (31%) “PDD-like” PD participants can be identified.

**Table 1:** Cohort demographics and clinical characteristics.

| **a** |  |  |  |  |  |  |  |
| **Variable** | **Control** | **PD** | **PDD** | **DLB** | **AD** | **Omnibus test** | **Post hoc tests** |
|---|---|---|---|---|---|---|---|
| ***n*** | 20 | 20 | 11 | 17 | 16 |  |  |
| **Age (years)** | 76.8 ± 8.6<br>62 – 90 | 74.2 ± 6.9<br>61 – 86 | 76.4 ± 5.3<br>68 – 83 | 79.1 ± 7.1<br>68 – 90 | 76.8 ± 5.9<br>63 – 84 | *p* = 0.3690 |  |
| **Sex (% male)** | 60.0% | 60.0% | 63.6% | 82.4% | 50.0% | *p* = 0.3990 |  |
| **BMI (kg/m<sup>2</sup>)** | 25.9 ± 3.2<br>20.2 – 29.7 | 25.3 ± 3.2<br>18.5 – 29.4 | 25.9 ± 3.2<br>20.5 – 29.8 | 27.5 ± 2.2<br>22.7 – 29.9 | 24.4 ± 3.8<br>17.9 – 29.4 | *p* = 0.0504 |  |
| **Disease duration (months since diagnosis)** | N/A | 53.2 ± 71.6<br>9 – 321 | 21.3 ± 31.8<br>1 – 109 | 17.8 ± 15.5<br>2 – 59 | 18.3 ± 16.8<br>3 – 65 | *p* = 0.2340 |  |
| **MoCA** | 28.4 ± 1.5<br>26 – 30 | 28.5 ± 1.1<br>26 – 30 | 17.0 ± 4.3<sup>†</sup><br>8 – 21 | 20.6 ± 4.7<br>10 – 29 | 15.8 ± 6.9<br>0 – 25 | ***p* < 0.0001** | Control, PD – PDD, DLB, AD |
| **MDS-UPDRS III**<br>assessed ON medication | N/A | 29.1 ± 17.0<br>1 – 68 | 57.3 ± 14.8<br>35 – 76 | 31.0 ± 16.0<br>8 – 66 | 16.8 ± 16.3<br>0 – 58 | ***p* < 0.0001** | PD, DLB, AD – PDD |
| **LEDD (mg/day)** | N/A | 391.2 ± 196.1<br>0 – 940 | 469.5 ± 295.1<br>0 – 848 | 54.7 ± 99.4<br>0 – 300 | N/A | ***p* < 0.0001** | PD, PDD – DLB |
| **b** |  |  |  |  |  |  |  |
| **Site** | **Control** | **PD** | **PDD** | **DLB** | **AD** | **Omnibus test** | **Post hoc tests** |
| **Newcastle** | 9 | 8 | 5 | 12 | 10 | ***p* = 0.0048** | Swansea – Cardiff |
| **Swansea** | 11 | 12 | 3 | 2 | 6 |  |  |
| **Cardiff** | 0 | 0 | 3 | 3 | 0 |  |  |

<sup>†</sup> One participant was unable to complete the MoCA. Their partial score is not included in this summary.
**a**, Demographic and clinical characteristics for the cohort. In total, 84 participants completed the study (20 PD, 11 PDD, 17 DLB, 16 AD, and 20 age- and sex-matched healthy controls). There was no statistically significant difference in age, sex, or BMI between groups (via Welch’s ANOVA or χ<sup>2</sup> tests); small differences between groups were accounted for in all statistical models presented in this work by including these demographic variables as covariates. Disease duration measured as months since diagnosis (in PDD, specifically dementia diagnosis) did not differ significantly between any groups and means were particularly similar between the dementia groups. As expected, there were statistically significant differences in clinical characteristics between groups. We measured the Montreal Cognitive Assessment score (MoCA); the Movement Disorder Society Unified Parkinson’s Disease Rating Scale score (MDS-UPDRS Part III); and the levodopa equivalent daily dose (mg/day, LEDD). Cognitive performance as measured via the MoCA score was higher in our control and cognitively intact PD groups (*p* < 0.05 via Games-Howell post hoc test). The most severe motor symptoms were found in the PDD group (*p* < 0.05). The levodopa equivalent daily dose was lower in the DLB group compared with the PD and PDD groups (*p* < 0.05), which reflects the typically poorer response to dopaminergic treatments in DLB. **b**, This was a multi-site study across three clinical centres in Newcastle, Swansea, and Cardiff. There was a statistically significant difference in recruitment rates per disease group between Swansea and Cardiff (p < 0.05 via Holm-adjusted pairwise χ<sup>2</sup> tests), which reflects the differing clinical specialties of these centres.

### Primary endpoint: AG:UAG predicts cognition and dementia status in PD and PDD

Circulating AG:UAG ratio was compared between PD and PDD participants (*n* = 17 PD, 10 PDD) and found to be reduced in PDD on average across prandial timepoints (log₂ fold change: Δ = −1.30, 95% CI: −2.52 to −0.09, *p* = 0.036; Fig. 1c). We did not observe disease-specific changes to postprandial dynamics in these data (*p* = 0.698 via omnibus test of interaction terms), and a similar reduction was found when only analysing the fasted baseline (Δ = −1.38, −2.68 to −0.07, *p* = 0.038; Fig. 1d). These results replicate those of our previous study (across prandial timepoints: reanalysed *p* = 0.006; fasted baseline: reanalysed *p* = 0.038). In a pooled analysis including our prior study (total *n* = 36 PD, 18 PDD), the aggregated evidence for this difference was very strong across timepoints (Δ = −0.97, −1.55 to −0.38, *p* = 0.0012; Fig. 1e) and strong at fasted baseline (Δ = −0.76, −1.35 to −0.17, *p* = 0.011; Fig. 1f). A simulation of our data with randomly mixed timepoints showed that failure to control for prandial timing substantially reduced the statistical power to detect a change between groups (Suppl. Fig. 1a).

The adjusted AG:UAG ratio across prandial timepoints was 37% lower per additional 5 kg/m² of participant BMI (8% to 56%, *p* = 0.015; Suppl. Fig. 1b). No clear association with age or sex was observed. We next investigated associations between AG:UAG ratio and clinical characteristics of PD and PDD (Fig. 1g). Across PD and PDD, there was strong evidence for an association between higher AG:UAG ratio and better cognitive performance (−29% per doubling of MoCA points lost, −44% to −10%, *p* = 0.004), and this was supported by very strong evidence in our previous study (*p* < 0.001) (Hornsby et al., 2020) and the pooled dataset including data from both the Hornsby and current studies (−27% per doubling of MoCA points lost, −36% to −16%, *p* < 0.001). We did not observe any association between AG:UAG ratio and the time since PD diagnosis. However, in PDD participants, there was weak evidence that each doubling of time since dementia diagnosis was associated with a −25% change to AG:UAG ratio (−49% to 12%, *p* = 0.159). We did not observe any clear association with motor symptom severity (MDS-UPDRS Part III score) or with dopaminergic treatment dose (LEDD). An extended analysis of participant demographics and clinical characteristics is presented in Suppl. Fig. 1b–c. Since differences in treatment dose between participants are a possible confounding variable, we performed a sensitivity analysis including LEDD as a covariate in the statistical model for our primary endpoint and found that the significance of the difference in AG:UAG ratio between the PD and PDD groups was slightly enhanced (*p* = 0.032; Suppl. Fig. 1d).

A classification model trained on the fasted baseline measurements of the pooled dataset was able to discriminate between PD and PDD participants by their plasma AG and UAG concentrations alone (Fig. 1h), with a modest cross-validated balanced accuracy of 71% (chance 50%; *p* < 0.001) and AUROC metric of 0.69 (*p* = 0.014). Based on this model of fasting AG and UAG data, a subpopulation of 11 (31%) “PDD-like” PD participants can be identified.

### Secondary endpoint: AG:UAG is increased in DLB and predicts cognition in AD

In the secondary analysis, the circulating AG:UAG ratio in other neurodegenerative disease groups was compared to healthy controls (*n* = 20 control, 17 DLB, 14 AD; Fig. 2a). In the DLB group, the AG:UAG ratio was elevated compared to controls (Δ = 0.86, 0.12 to 1.6, *p* = 0.023). Aligned with this, the data for PD and AD were also most compatible with an increased ratio (PD: Δ = 0.74, −0.27 to 1.7, *p* = 0.152; AD: Δ = 0.51, −0.51 to 1.5, *p* = 0.328). In contrast, PDD was most compatible with a decreased ratio (Δ = −0.57, −1.8 to 0.6, *p* = 0.352).

**Figure 2:**
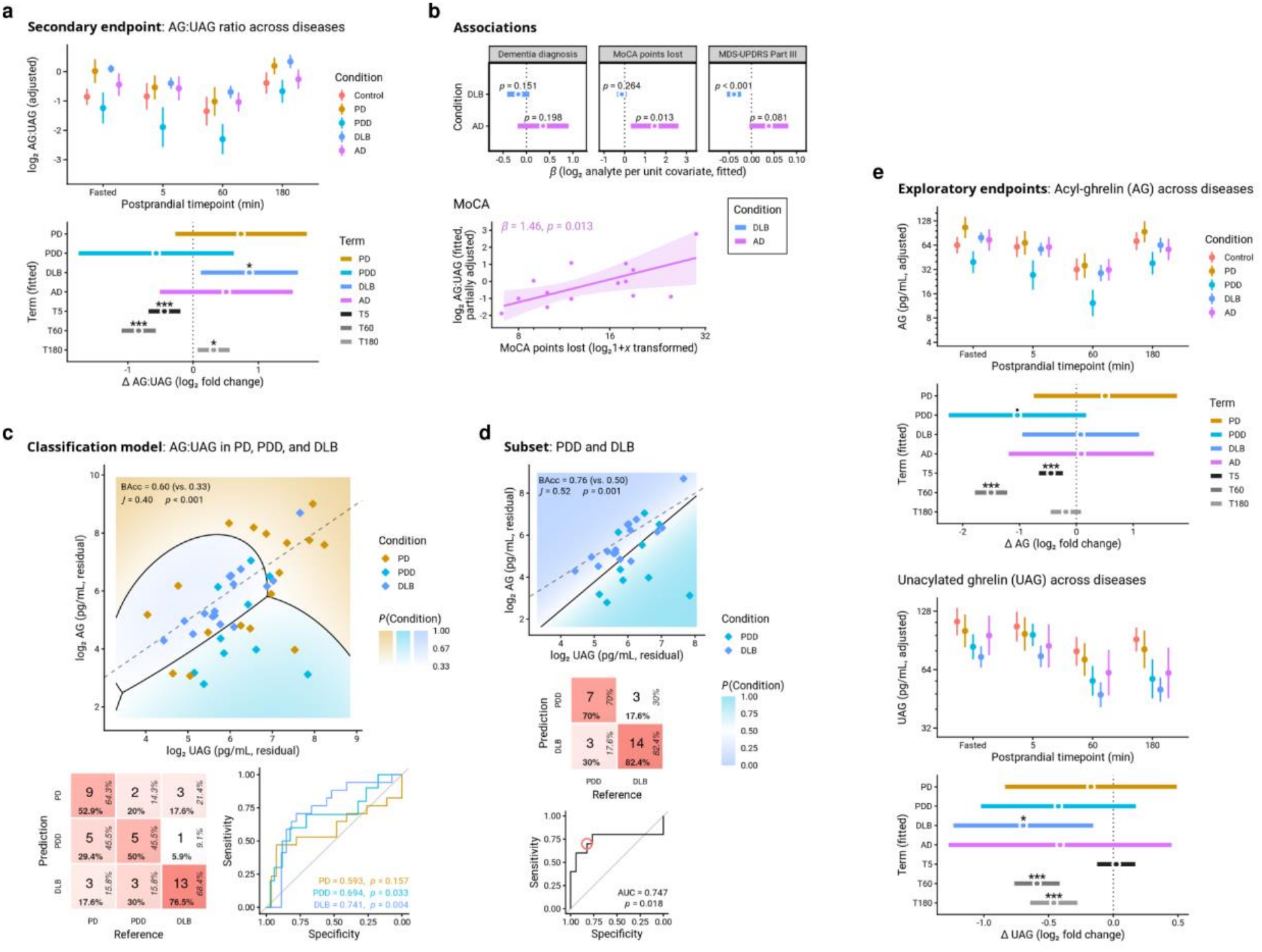
AG:UAG is increased in DLB and predicts cognition in AD. **a**, Comparison of plasma AG:UAG between PD (*n* = 17), PDD (*n* = 10), DLB (*n* = 17), AD (*n* = 14), and age- and sex-matched healthy controls (*n* = 20). *Upper:* Distribution of AG:UAG adjusted for age, sex, and BMI shown via mean and SE lines. *Lower:* Forest plot showing the mean and 95% CIs for the contrast between the control group and each disease group, and between the fasted baseline and each subsequent timepoint (dotted line: no difference). We find that AG:UAG is significantly increased in DLB (*p* < 0.05). The significant timepoint terms represent the expected postprandial drop and recovery. **b**, Associations between AG:UAG and clinical characteristics in DLB and AD. We highlight the association with cognitive impairment (MoCA points lost) in AD (partial residual plot), for which we find strong evidence (180% increase in AG:UAG per doubling of MoCA points lost, 95% CI: 23% to 510%, *p* = 0.013). **c**, A classification model trained on data across all prandial timepoints separates DLB, PDD, and PD participants based on adjusted AG and UAG measurements (including residualisation against the timepoint variable). Each participant is represented by their mean adjusted and residualised measurement across timepoints (diamonds). The shape of the decision boundary (black line) suggests three clusters: PD participants with intact total ghrelin, DLB participants with reduced total ghrelin but intact AG:UAG ratio, and PDD participants with both reduced total ghrelin and reduced AG:UAG ratio. Balanced accuracy is 60% (chance is 33%; *p* < 0.001 via one-sided Wald *z*-test). *Bottom left:* Confusion matrix for the classifier, showing class recalls (53% PD, 50% PDD, 77% DLB). DLB is the most tightly clustered class in this dataset. Off-diagonal entries show misclassified participants, indicating a ghrelin profile more typical of a different Lewy body disease. *Bottom right:* one-against-others ROC curves for each class, showing moderate performance in identifying DLB (AUC = 0.741; *p* = 0.004 via one-sided Mann-Whitney *U* test) and PDD (AUC = 0.694; *p* = 0.033), but poorer performance in PD due to a subpopulation of “PDD-like” participants (AUC = 0.593, *p* = 0.157). **d**, A classification model as **c** but including only PDD and DLB participants. The decision boundary separates high AG:UAG ratio, as DLB, from low AG:UAG ratio, as PDD. Balanced accuracy is 76% (chance is 50%; *p* = 0.001). *Middle:* Confusion matrix showing class recalls (70% PDD, 82% DLB). Bottom: ROC curve for the classifier, showing moderate performance (AUC = 0.747; p = 0.018). The optimal threshold is indicated (red: *Sp* = 0.824, *Sn* = 0.700). **e**, Comparison of AG (upper) and UAG (lower) between groups. There is weak evidence for a decrease in AG in the PDD group (*p* < 0.1), and moderate evidence for a decrease in UAG in the DLB group (*p* < 0.05). These drive a decrease and increase in the AG:UAG ratio respectively.

We extended our analysis of clinical characteristics to these groups (Fig. 2b). In the AD group, there was strong evidence for an inverse association between AG:UAG ratio and cognitive performance (180% per doubling of MoCA points lost, 23% to 510%, *p* = 0.013), which is opposite in direction to the association we identified in PDD. In the DLB group, there was very strong evidence for an inverse association between AG:UAG ratio and motor symptom severity (−24% per 10 points of MDS-UPDRS Part III score, −32% to −15%, *p* < 0.001). We also found weak evidence for associations between AG:UAG and time since dementia diagnosis (DLB: −11% per doubling of time, −25% to 5%, p = 0.151; AD: 28% per doubling of time, −12% to 88%, p = 0.198; Fig. 2b).

Based on the observation that AG:UAG ratio is decreased in PDD and increased in DLB, we compared this ratio between PDD and DLB and found strong evidence that these groups differ, with DLB elevated relative to PDD (Δ = 1.4, 0.31 to 2.5, *p* = 0.012). Following this, a multinomial classification model was trained to discriminate between PD, PDD, and DLB participants based on their plasma AG and UAG concentrations across all prandial timepoints (Fig. 2c). The classifier achieved a modest cross-validated balanced accuracy of 60% (chance 33%; *p* < 0.001), with the model classifying DLB most proficiently (AUROC metric = 0.74, *p* = 0.004), which suggested a distinct profile of circulating ghrelin balance is predominant in each of these Parkinsonian disorders. A similar binomial model classifying only PDD and DLB (Fig. 2d) achieved a fair cross-validated balanced accuracy of 76% (chance 50%; *p* = 0.001) and AUROC metric of 0.75 (*p* = 0.018). A stratification of the pooled cohorts via an AG:UAG ratio reference range derived from control participants reveals overrepresentation of PDD participants amongst those with low AG:UAG and overrepresentation of DLB and AD participants amongst those with high AG:UAG (Suppl. Fig. 2a).

### Exploratory endpoint: AG:UAG changes are driven by AG in PDD and by UAG in DLB

An exploratory analysis was conducted with similar comparisons for the plasma concentrations of metabolic hormones, AG, UAG, LEAP2, and insulin (Fig. 2e; Suppl. Fig. 2b–c). We found that the lower AG:UAG ratio in PDD was driven by lower AG (Δ = −1.0, −2.2 to 0.17, *p* = 0.093), which appeared to be unique among the disease groups; notably, we did not find evidence for any change in AG concentration between the PD and control participants. Conversely, the data suggested a lower UAG concentration across the disease groups, and most substantially in DLB, which drove the elevated AG:UAG ratio in this group (Δ = −0.70, −1.2 to −0.16, *p* = 0.012).

We could not conclusively detect any group differences in LEAP2, though the data are broadly suggestive of an elevation in all disease groups (Suppl. Fig. 2b). In the insulin data, we detected disease-specific changes in postprandial dynamics (*p* = 0.031 via omnibus test of interaction terms). The interaction terms revealed a reduced insulin peak at the 60 minute postprandial timepoint that may be present across the neurodegenerative disease groups but was most evident in PDD (Δ = −0.75, −1.5 to −0.026, *p* = 0.042; Suppl. Fig. 2c). An analysis associating these measurements with demographic variables and clinical characteristics is presented in Suppl. Fig. 2d–e.

### Post hoc analysis: AG:LEAP2 predicts cognition oppositely in PDD and AD

The AG:LEAP2 ratio is of increasing interest as a marker of neurodegeneration. In a post hoc analysis, we calculated this ratio and found it was uniquely decreased in the PDD group compared to controls (Δ = -1.3, -2.5 to -0.11, *p* = 0.033; Fig. 3a). The evidence for a difference between the PDD and control groups was stronger for the AG:LEAP2 ratio than for AG:UAG ratio, and also stronger than for AG or LEAP2 alone, due to the multiplicative effect of decreased AG and increased LEAP2. An extended analysis of demographic associations found weak evidence for decreases in AG:LEAP2 ratio with age and BMI (Suppl. Fig. 3a). Within the PDD group, there was strong evidence for an association with cognitive performance, with higher AG:LEAP2 ratio having better cognitive performance (−89% per doubling of MoCA points lost, −98% to −39%, *p* = 0.0114 We also found weak evidence that participants in the age-matched healthy control group had a similar association between higher AG:LEAP2 and better cognition (*p* = 0.075; Suppl. Fig. 3b). However, in AD, the association was opposite in direction, with lower AG:LEAP2 ratio linked to better cognition (890% per doubling of MoCA points lost, 120% to 4300%, *p* = 0.003).

**Figure 3:**
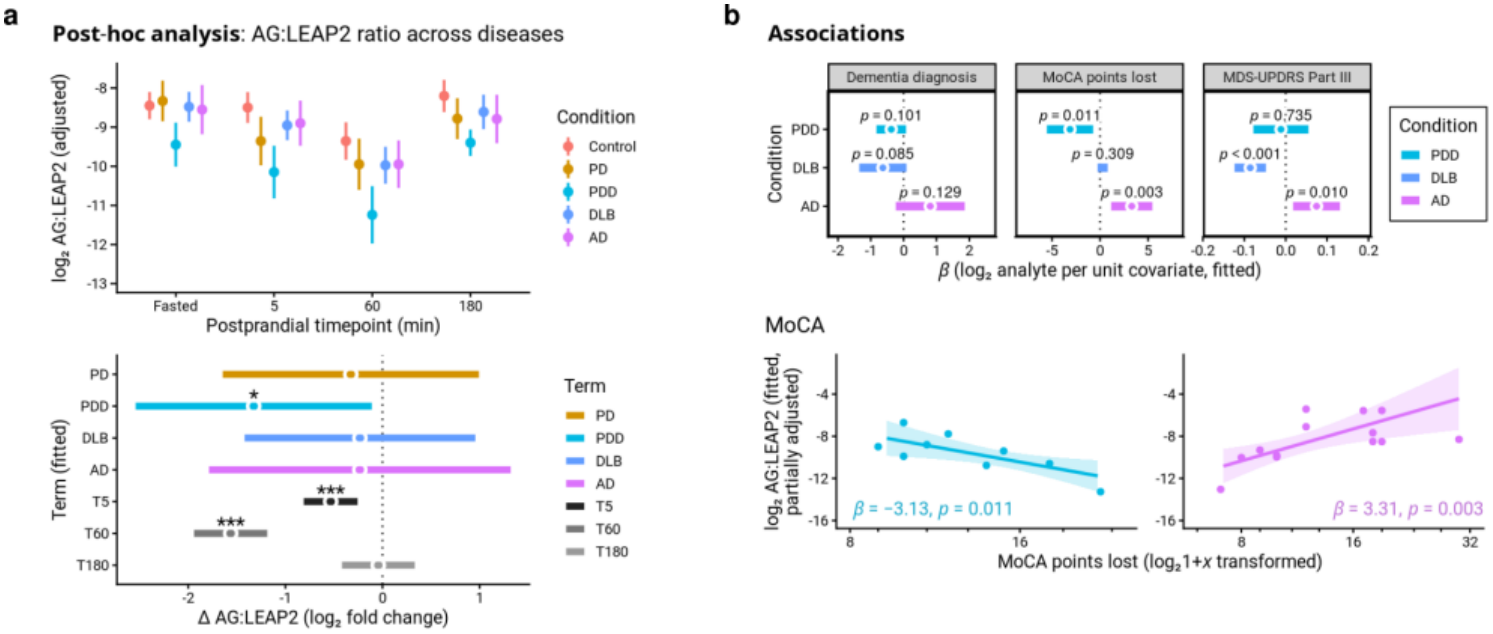
AG:LEAP2 predicts cognition oppositely in PDD and AD. **a**, Comparison of plasma AG:LEAP2 between PD (*n* = 17), PDD (*n* = 10), DLB (*n* = 16), AD (*n* = 13), and age- and sex-matched healthy controls (*n* = 20). *Upper:* Distribution of AG:LEAP2 adjusted for age, sex, and BMI shown via mean and SE lines. *Lower:* Forest plot showing the mean and 95% CIs for the contrast between the control group and each disease group, and between the fasted baseline and each subsequent timepoint (dotted line: no difference). We find that AG: LEAP2 is significantly decreased in PDD (p < 0.05). The significant timepoint terms represent the expected postprandial drop and recovery. **b**, Associations between AG:LEAP2 and clinical characteristics in PDD, DLB, and AD. We highlight the association with cognitive impairment (MoCA points lost) in PDD and AD, for which we find strong evidence opposite in direction (PDD: −89% per doubling of MoCA points lost, 95% CI: −98% to −39%, *p* = 0.011; AD: 890% per doubling of MoCA points lost, 120% to 4300%, *p* = 0.003).

## Discussion

As the search for disease-modifying treatments for synucleinopathies continues, there is a pressing need for readily accessible blood-based biomarkers that identify underlying disease mechanisms and subtypes, enable clinical trial stratification for the discovery of novel therapeutics, and track disease progression.

Here, we report distinct profiles of ghrelin dysregulation in PD, PDD, DLB, and AD. The primary aim of our study was to validate our previously reported finding of a reduced AG:UAG ratio in PDD compared with cognitively intact PD in a distinct participant cohort (Hornsby et al., 2020). We met this aim, showing a reduction consistent with our previous finding. Across Parkinson’s disease participants with and without dementia, we found that a higher AG:UAG ratio was associated with better cognitive performance. In our secondary aim, we explored AG:UAG across other dementia types, hypothesising that there would also be changes to AG:UAG in these diseases. In contrast to PDD, the DLB cohort had an increase in AG:UAG ratio in our data, suggesting an opposite profile of ghrelin dysfunction. Similarly, in AD, our data were consistent with an elevation in AG:UAG ratio and showed that those with higher AG:UAG ratio had poorer cognitive performance within this group. These data demonstrate that dysfunction in the ghrelin system is associated with neurodegeneration and dementia in a disease-specific manner which is likely to reflect underlying cellular and molecular mechanistic differences.

Across PD and Lewy body dementias, two distinct patterns of synucleinopathy are seen in post-mortem brain tissue: a caudo-rostral pattern with the most severe burden of inclusions in the brain stem, and an amygdala-centred pattern in the brain’s central regions (Borghammer et al., 2021). It is theorised that these two patterns result from the initial seeding of misfolded α-synuclein in the gut (“body-first”) and in the olfactory bulb (“brain-first”), respectively (Borghammer et al., 2022). There is substantial evidence that pathogenic α-synuclein travels between neurones in a prion-like fashion (Desplats et al., 2009), and specifically, that it can spread from the gut to the brain via the vagus nerve (Kim et al., 2019). More recently, it was found that synucleinopathy initiated in the gut can alternatively propagate via the sympathetic nervous system (Van Den Berge et al., 2019; Andersen et al., 2025), which suggests a subcategorisation of body-first PD into parasympathetic and sympathetic subtypes. Ghrelin is secreted from enteroendocrine cells (EECs), which express α-synuclein and are synaptically innervated by the enteric nervous system (Bohórquez et al., 2015; Chandra et al., 2017). Notably, in an organoid model, EECs were shown to transfer α-synuclein to vagal neurones (Chandra et al., 2023). The regulation of circulating ghrelin is disrupted both by damage to EECs (Osawa et al., 2005) and to the vagus nerve (Williams et al., 2003), suggesting a mechanism by which ghrelin dysregulation may be caused by body-first synucleinopathy. Dementia risk in PD is strongly associated with prodromal and early-stage features attributed to body-first synucleinopathy, most notably REM sleep behaviour disorder and cardiovascular autonomic dysfunction (Postuma et al., 2012; Anang et al., 2017). DLB, too, is predominantly associated with features thought to represent body-first pathology and has been argued to be a form of Lewy body dementia not fundamentally different to PDD but accelerated by the presence of high AD co-pathology (Borghammer et al., 2024). Gastrointestinal transit time is slowed in PD (Knudsen et al., 2017), and importantly, constipation in early-stage PD is linked to faster onset of dementia, with more severe constipation leading to the fastest onset (Camacho et al., 2021). AG stimulates gastric emptying vagally (Masuda et al., 2000) and enhances motility in the small intestine via cholinergic enteric neurones (Edholm et al., 2004); GHS-R1a in the lumbosacral defecation centre stimulates defecation both when activated by an agonist (Shimizu et al., 2006) and by modulating dopamine receptor D2R signalling (Furness et al., 2021). We suggest that our finding of a deficit in circulating AG:UAG ratio in PDD compared to PD is a marker of ghrelin system dysfunction which may be linked mechanistically to a more severe body-first phenotype in these participants.

The molecular mechanisms of central ghrelin signalling linking to motor and cognitive function are particularly complex. GHS-R1a is promiscuous across many downstream signalling pathways in neurones: the canonical nutrient-sensing pathway, G_αq/11_ to Ca²⁺/CaMKK2–AMPK (Anderson et al., 2008); two pathways linked to neuronal excitability, G_αi/o_ to reduced cAMP/PKA–CREB (Navarro et al., 2016) and G_αs/olf_ to increased cAMP/PKA–CREB (Cuellar & Isokawa, 2011); a pathway regulating synaptic connectivity, G_α12/13_ to RhoA/ROCK (M’Kadmi et al., 2015; Garbett et al., 2024); agonism-dependent internalisation via GRK2–β-arrestin-2 (Bouzo-Lorenzo et al., 2016); and agonism-independent internalisation via direct recruitment of μ-AP2 (Damian et al., 2012). GHS-R1a is rapidly desensitised upon stimulation; the GHS-R1a–β-arrestin complex is metastable following internalisation, resulting in slow recycling (Camiña et al., 2004). Uniquely, the receptor has substantial constitutive activity, with basal activation of the G_αq/11_ pathway at around 50% of maximum (Holst et al., 2003). GHS-R1a has two endogenous ligands: acyl-ghrelin, an agonist which preferentially increases G_αq/11_ and GRK2–β-arrestin-2 signalling (M’Kadmi et al., 2015), and LEAP2, a competitive inverse agonist that abolishes constitutive activity (M’Kadmi et al., 2019). UAG does not interact with GHS-R1a at physiological concentrations and likely exerts its activity via a hitherto unidentified receptor (Toshinai et al., 2006). A truncated isoform of GHS-R1a, GHS-R1b, has no signalling activity of its own and instead modulates GHS-R1a signalling through dimerisation, acting as a regulatory subunit that enhances its trafficking to the cell surface but attenuates its signalling (Navarro et al., 2016). GHS-R1a is expressed in the dentate gyrus (DG) (Hornsby et al., 2016), and AG signalling enhances adult hippocampal neurogenesis and pattern separation (Kent et al., 2015). Conversely, UAG signalling impedes neurogenesis and spatial memory (Hornsby et al., 2020). GHS-R1a also dimerises with other GPCRs to modulate their activity, most notably the dopamine receptor D1R in the dentate gyrus. Dimerisation with D1R redirects its signalling activity to the noncanonical G_αq_ pathway and this was necessary for dopamine receptor agonism to activate hippocampal plasticity (Kern et al., 2015). Importantly, GHS-R1a antagonism abolished the G_αq_-mediated output of these heteromers without restoring canonical G_αs_/cAMP signalling. In otherwise healthy mice, localised GHSR overexpression in dCA1 inhibitory interneurones enhanced spatial memory (Li et al., 2021), while overexpression in dCA1 excitatory pyramidal neurones impaired object-location recognition (Zhang et al., 2024). These studies showed that the effect of the ghrelin receptor is highly dependent on neuronal subtype, and despite the importance of AG signalling in neurogenesis and GHS-R1a–D1R dopamine signalling in plasticity, excess constitutive GHS-R1a signalling can be deleterious to memory retrieval in some contexts. In the substantia nigra, GHS-R1a dimerises with the dopamine receptor D2R. Antagonism of GHS-R1a within the substantia nigra impaired motor coordination in healthy mice, and GHS-R1a expression was reduced in dopaminergic neurones derived from PARK2-patient-derived iPSCs, suggesting that loss of nigral GHS-R1a signalling contributes to motor dysfunction in PD (Suda et al., 2018). Notably, the abundance of GHS-R1a–D2R heterodimers was found to be reduced by MPTP, and D2R agonism ameliorated MPTP-induced nigral dopaminergic damage in a GHS-R1a-dependent manner (Tang et al., 2023). Together with the hippocampal GHS-R1a–D1R complex described above, this establishes the importance of the ghrelin receptor for dopaminergic signalling in both the cognitive and motor domains.

Preclinical and clinical evidence supports the neuroprotective and immunomodulatory roles of ghrelin signalling. Peripheral administration of AG attenuates loss of dopaminergic neurones in the 6-OHDA (Rees et al., 2023) and MPTP toxin models of PD (Bayliss et al., 2016a), with the proposed mechanism of neuroprotection being UCP2-driven increase of mitochondrial capacity (Andrews et al., 2009) triggered by GHS-R1a–AMPK signalling (Bayliss et al., 2016b). Simultaneously, AG also attenuates microglial and astrocytic activation (Bayliss et al., 2016a). More recently, GHS-R1a signalling was found to attenuate the dysfunction of autophagic flux induced by 6-OHDA (He et al., 2020), and knockout of GHSR was found to aggravate dopaminergic neurodegeneration induced by MPTP via a mechanism dependent on KLF4, a key regulator of autophagy (Xiao et al., 2024). Notably, AG treatment also decreased the phosphorylation and accumulation of α-synuclein in the MPTP model (Wang et al., 2020). Consistent with this, there is clinical evidence linking reduced ghrelin with neurodegenerative diseases. A deficit of circulating AG was identified in an early sporadic PD cohort (Song et al., 2017). Similarly, lower circulating total ghrelin was observed in behavioural variant frontotemporal dementia (bvFTD) despite the known association between bvFTD and hyperphagia (Woolley et al., 2014). Here, we add to this corpus with our finding that the AG:UAG ratio is both reduced and linked to cognitive performance in PDD, while being elevated in DLB. Peripheral immunity is also thought to play a role in the progression of synucleinopathies. In PD, circulating T cells exhibit increased reactivity to α-synuclein (Sulzer et al., 2017), which may follow their priming via α-synuclein antigen presentation by tissue-resident macrophages in the gut (De Schepper et al., 2026). Accumulation of α-synuclein in the midbrain recruits infiltrating CD4+ and CD8+ T cells, which contribute to neuroinflammation and the loss of dopaminergic neurones (Williams et al., 2021). Similar processes underlie neuroinflammation in multiple system atrophy, in which α-synuclein drives clonal expansion of α-synuclein-reactive CD8+ T cells that express a brain-homing programme (Moon et al., 2026). In the peripheral immune compartment, AG mediates anti-inflammatory immunomodulation, reducing pro-inflammatory cytokine production in macrophages (Waseem et al., 2008) as well as monocytes and T cells (Dixit et al., 2004; Xu et al., 2015). Importantly, AG is also secreted by T cells and it has been argued that changes to this autocrine regulation during ageing contribute to age-related inflammation (Dixit et al., 2009). Whether other circulating leukocytes respond directly to ghrelin signalling is not established; expression surveys also implicate neutrophils, B cells, and NK cells, but without functional follow-up (Noh et al., 2022). As well as its direct interaction with cell surface receptors on immune cells, ghrelin was also found to have a vagus-dependent anti-inflammatory effect following organ injury (Wu et al., 2008). Notably, AG is decreased in proliferative diabetic retinopathy and inversely correlates with neutrophil activation across disease stages (Trotta et al., 2024). These results are consistent with decreased ghrelin signalling leading to increased pro-inflammatory immune states. Proinflammatory cytokines such as TNF, IL-1β, and IL-2 are elevated in PD serum (Williams-Gray et al., 2016), while increased plasma IL-6 predicts cognitive decline in longitudinal cohorts (Bartl et al., 2023). Notably, these cytokines are among those that rise when T cell ghrelin signalling is lost (Dixit et al., 2009), suggesting that the observed deficit in PDD could drive progression through the exacerbation of neuroinflammation.

Ghrelin is one part of a wider milieu of metabolic and energy status signalling hormones, of which insulin has been most widely studied. In our cohort of cognitively intact PD without type 2 diabetes, observed insulin dynamics were consistent with a smaller postprandial response, as previously reported (Marques et al., 2018). In PDD, DLB, and AD, we observe a delayed response consistent with insulin resistance, including an elevated fasting baseline, as established in AD (Kuusisto et al., 1997).

In recent years, the endogenous ghrelin receptor inverse agonist, LEAP2, has also been identified as having mechanistic and clinical importance. Age-related cognitive decline in otherwise healthy individuals has been linked to changes in circulating ghrelin and LEAP2, with AG:LEAP2 ratio falling with age and higher AG:LEAP2 ratio associated with better cognitive performance (reported as “LEAP2/AG”; Tian et al., 2023a). Aged mice with raised AG:LEAP2 ratio following partial silencing of LEAP2 had improved cognition and reduced hippocampal degeneration. Here, we were able to reproduce the association between higher AG:LEAP2 and better cognitive performance in aged healthy controls. Recent clinical data has now associated LEAP2 with disease states. In a study of amyotrophic lateral sclerosis (ALS), participants with the disease had an overall reduction in AG:LEAP2 ratio (reported as “LEAP2:ghrelin”; Howe et al., 2024), while LEAP2 is elevated in rheumatoid arthritis (Francisco et al., 2020). Here, we showed that the AG:LEAP2 ratio was also reduced in PDD, with higher AG:LEAP2 ratio associated with better cognitive performance.

The dysfunction of the ghrelin system in AD appears to be distinct. GHS-R1a has increased expression in the AD hippocampus in both humans and mouse models of the disease (Tian et al., 2019). Importantly, in 5×FAD mice, amyloid beta (Aβ) acts as an antagonist of GHS-R1a that, through its binding and inhibitory effect, prevents it from dimerising with the dopamine receptor D1R (Tian et al., 2019). By a distinct route, in humanised Aβ knock-in mice persistently raised circulating AG drove β-arrestin internalisation of the receptor, further disrupting D1R dimerisation (Tian et al., 2023b). Overexpression of GHS-R1a in dCA1 excitatory pyramidal neurones was proposed as the mechanism for deficits in spatial memory in the APP/PS1 mouse model of AD (Zhang et al., 2024). In humans, AG is elevated in AD (Yoshino et al., 2018), and higher AG is associated with worse cognitive performance in patients with mild cognitive impairment consistent with early AD (Cao et al., 2018). Here, our results support this association, with our data showing that both AG:UAG ratio and AG:LEAP2 ratio are strongly linked with poorer cognition in AD. The direction of this effect is opposite to PD and PDD where participants with higher AG:UAG and AG:LEAP2 ratios had better cognition. These opposing directions of association with cognition may reflect the emerging picture of distinct ghrelin system dysfunction specific to AD. Further to this, increased prevalence and severity of AD copathology may offer a mechanistic explanation for the unique ghrelin profile observed in DLB.

Much work has been undertaken to understand changes to the postprandial dynamics of the ghrelin system in disease, with initial measurements of postprandial total ghrelin (Unger et al., 2011) and AG (Song et al., 2017) in PD highlighting blunted and delayed recovery. Here, we differ from these studies by reporting the AG:UAG and AG:LEAP2 ratios. We characterised both fasting and postprandial ratios and our data suggest that measurement of AG:UAG and AG:LEAP2 ratios at a single timepoint is sufficient to characterise disease-specific ghrelin system dysfunction in PD, PDD, and DLB. This aligns with recent work in ALS, in which a single postprandial measurement of AG:LEAP2 at the 60 min timepoint was sufficient to characterise and stratify the disease group (reported as “LEAP2:ghrelin”; Howe et al., 2024).

There is currently no blood-based biomarker that can reliably identify underlying mechanistic differences between subtypes of Lewy body disease. Given that AD co-pathology is substantially more prevalent in DLB than in PDD at autopsy and on amyloid PET (Petrou et al., 2015; Hepp et al., 2016), plasma p-tau217 might be expected to separate the two; however, a recent study compared them directly and found no difference (Hannaway et al., 2025). A recent study of conformational species of α-synuclein suggested that the abundance in plasma of two species, considered together, had moderate power to classify participants diagnosed with sporadic Parkinson’s disease without dementia versus those diagnosed with dementia with Lewy bodies (Kannarkat et al., 2025). In our cohort, we separated cognitively intact PD from PDD, validating our previous study (Hornsby et al., 2020), and PDD from DLB participants via AG:UAG and AG:LEAP2 ratios. These data suggest that these pathologies are linked to distinct profiles of ghrelin system dysfunction. We now hypothesise that ghrelin system dysfunction signals part of the underlying mechanistic differences between these closely related diseases.

We have conducted the first study comparing the circulating levels of ghrelinergic biomarkers, the AG:UAG ratio and the AG:LEAP2 ratio, across several Lewy body diseases and Alzheimer’s disease. There is increasing interest in cross-dementia studies seeking blood-based biomarkers that reflect the underlying mechanistic differences in pathology between diseases, such as in the recent profiling of plasma proteins across AD, DLB, and frontotemporal dementia (Bellomo et al., 2026). In Lewy body diseases such as PD, differences in ghrelin profile may be linked to underlying brain-first or gut-first pathogenesis. In this study, we showed that the ghrelin profile differs between PD, PDD, and DLB. We suggest that ghrelin profiles could form part of the cohort stratification strategy in future research of these diseases. Particularly, our analysis identified a population of PD participants with a PDD-like ghrelin profile, and we hypothesise that these PDD-like individuals will exhibit an increased rate of progression to dementia. This subpopulation should be a target for future longitudinal studies and may be of particular interest in clinical trial stratification for ghrelinergic therapeutics.

## Methods

This was a registered experimental study involving humans (IRAS ID: 288862; ClinicalTrials.gov ID: NCT05381090) with ethical approval (REC reference: 21/WA/0049). Research governance was maintained by Swansea University. The study was designed and conducted consistently with the Declaration of Helsinki in accordance with the ICH E6 GCP guideline for good clinical practice and the Mental Capacity Act 2005. Informed consent was required from each participant or, if unable, from their carer or legal representative.

The study followed a cross-sectional design with groups for PD, PDD, DLB, AD, and control participants. Participants attended two visits no more than one month apart. During the first visit, demography and clinical history were established, including levodopa equivalent daily dose (mg/day LEDD) (Tomlinson et al., 2010) if applicable, and cognitive assessments were administered: the Montreal Cognitive Assessment (MoCA) (Nasreddine et al., 2005) for all participants, and IQCODE (Jorm, 1994), the Movement Disorder Society Unified Parkinson’s Disease Rating Scale Part III (MDS-UPDRS III) (Goetz, et al., 2008), and the North-East Visual Hallucinations Interview (NEVHI) (Mosimann, et al., 2008) for non-controls. Participants fasted for ≥ 12 hours prior to the second visit. If applicable, participants also temporarily stopped use of cholinesterase inhibitors: galantamine tablets or capsules and rivastigmine patches were stopped ≥ 24 hours prior, and rivastigmine tablets ≥ 12 hours prior. The second visit took place between 09:00–12:00. A standardised liquid meal (350 kcal, 237 mL; Ensure Plus vanilla nutrition supplement drink, cat. no. 62932) was administered, with blood samples collected at fasted baseline and at 5, 60, and 180 minutes postprandially.

Recruitment took place between February 2022 and February 2025. Visits were conducted across three sites: Swansea (Richard Weiser Parkinson’s Centre, Swansea Bay University Health Board), Cardiff (Memory Clinic, Cardiff and Vale University Health Board), and Newcastle (Clinical Ageing Research Unit, Newcastle upon Tyne NHS Foundation Trust). Control participants were preferentially recruited to approximate the age and sex distribution of the dementia groups following a frequency matching approach.

Participants were required to be aged ≥ 60 years. Diagnostic criteria for inclusion in disease groups were as follows. PD: diagnosis of PD by a movement disorder specialist; MoCA score ≥ 26/30; no evidence of cognitive impairment. PDD: diagnosis of PD by a movement disorder specialist; meets the criteria for probable PDD per the MDS Task Force (Emre et al., 2007), which specifies onset of motor symptoms at least 1 year prior to onset of dementia; MoCA score ≤ 21/30. DLB: meets the criteria for probable DLB per the fourth consensus report of the DLB Consortium (McKeith et al., 2017), which specifies onset of dementia before or concurrently with (i.e. less than 1 year after) onset of motor symptoms. AD: meets the criteria for probable AD per the 2011 NIA-AA workgroup recommendations (McKhann et al., 2011).

Candidate participants were excluded if they used tobacco or had a significant active comorbidity. As metabolic and gastrointestinal disease alter levels of metabolic hormones, we excluded those having a BMI less than 15 or greater than 30; greater than 5 kg weight change over the preceding 3 months; type I or type II diabetes mellitus, except when diet-controlled; comorbid gastrointestinal disease (e.g. coeliac, active colitis, active gastric ulcers within the preceding 1 year), except gastroesophageal reflux and hiatus hernia; or vagotomy. To ensure clear assessment of cognitive function, we excluded those currently affected by major depression or using antipsychotic medication. As the study design required blood draws, we excluded those deemed to have difficult venous access. We excluded patients using co-careldopa intestinal gel (Duodopa) or being treated with deep brain stimulation. Exclusion criteria ensuring clear assignment to control or disease groups were as follows. Control: MoCA score < 26/30; evidence of Parkinsonism; evidence of dementia or mild cognitive impairment (MCI). PD: evidence of dementia or MCI. AD: evidence of Parkinsonism or frontotemporal dementia. A minimum sample size of 15 participants per group was derived from a pilot study, comparing AG:UAG area under curve (AUC) values between PD, PDD, and control participants (*f* = 0.53; G*Power 3.1). Recruitment targets were set at 20 per group to accommodate attrition.

One serious adverse event occurred during this study, which was unrelated to study procedures but resulted in the participant’s hospitalisation and withdrawal (Fig. 1b). Additionally, one mild adverse advent was logged for bleeding from the site of cannulation.

Blood samples were collected during the second visit of the study. As described above, blood was collected at fasting baseline, then at 5, 60, and 180 minutes following a standardised liquid meal. A venous cannula was inserted into a vein and kept patent with a 0.9% saline flush. A small amount of blood (< 1 mL) was drawn prior to each sample to ensure that it was not contaminated with saline. At each timepoint, a blood sample was collected in four 9 mL EDTA tubes (VACUETTE K3E, Greiner Bio-One, cat. no. 455036). At the fasted baseline and at the 180 minute timepoint, an additional four 9 mL lithium heparin tubes (VACUETTE LH, Greiner Bio-One, cat no. 455084) were collected.

AEBSF (Sigma-Aldrich, cat. no. A8456) was immediately added to the EDTA tubes to a final concentration of 2 mg/mL to protect the acyl-ghrelin in the sample from degradation (Blatnik & Soderstrom, 2011). All samples were processed within 10 minutes of collection by centrifugation at 2000 × *g* for 15 minutes at 4 °C.

Sample processing followed stringent protocols to ensure sample integrity and participant confidentiality. Plasma was transported in compliance with World Health Organization guidance WHO/HSE/GCR/2015.2. Designated research staff verified subject identity, applied anonymised identifiers, and ensured the secure, labelled transport of all biospecimens. Samples were assessed for integrity (e.g. clotting or lysis) upon receipt at the laboratory, logged, and archived at −80 °C in locked, temperature-monitored freezers.

AG and UAG were measured via AChE sandwich ELISA at 414 nm (Bertin Bioreagent Human AG Easy Sampling Kit, cat. no. A05306; UAG, cat. no. A05319). Insulin was measured via HRP sandwich ELISA at 450 nm with background correction at 570 nm (R&D Systems Human/Canine/Porcine Insulin DuoSet, cat. no. DY8056-05). LEAP2 was measured via HRP competitive ELISA at 450 nm (Phoenix Pharmaceuticals LEAP-2 38-77 Human / 37-76 Mouse EIA Kit, cat. no. EK-075-40). The manufacturers conducted pre-study validation for the human plasma matrix which we followed with in-study validation as per the fit-for-purpose framework (Lee et al., 2006). All measurements were conducted according to manufacturer’s instructions with samples diluted to the validated dilution factor. Measurements were made in duplicate. Operators were blinded to experimental group but not to the anonymised participant number or timepoint.

All plates included the calibration standards provided which spanned the range of quantification validated by the manufacturer. Each plate’s calibrators were fit to a 4PL standard curve. The AG, UAG, and Insulin curves were fit using the R *drc::drm* function with 1/*y* weighting which was chosen empirically following the mean-variance trends (FFPF Appendix C; Suppl. Fig. 4). The LEAP2 curves were fit using the manufacturer’s recommended software workflow (MyAssays Online) which implemented unweighted 4PL.

Although the ICH M10 framework for study sample analysis does not formally apply to biomarker studies, we planned our analysis in accordance with it where applicable. Intra-assay and inter-assay CV values were mostly typical but ran high in the LEAP2 assays associated with our exploratory aim (intra-assay: AG 15.4%, UAG 12.3%, Insulin 8.2%, LEAP2 20.8%; inter-assay: AG 17.3%, UAG 13.1%, Insulin 6.8%, LEAP2 31.7%). For the AG, UAG, and LEAP2 assays, each plate included a manufacturer-provided QC sample which was checked by the operators in accordance with their guidelines (no plates were rejected). Due to insufficient material, a small number of participants could not be included in the insulin and LEAP2 assays associated with our exploratory objective (Insulin: 1/84, LEAP2: 2/84). A small number of measurements had outlying replicate CV values (exceeding 85%, i.e. 4 fold change) indicating excessive disagreement between duplicates and these discordant measurements were rejected (ICH M10 § 4.3.4; AG: 12/336 samples, UAG: 5/336, Insulin: 1/332, LEAP2: 10/328). For the AG and UAG assays supporting our prespecified primary endpoint, these samples were reassayed (no reassayed samples were rejected). It was noticed by the operators that the AG measurements for some participants consistently exceeded the quantifiable range (> 500 pg/mL ULOQ) across all timepoints: matrix interference was suspected, plausibly due to heterophile antibodies, and these samples were reassayed at 1:20 dilution as a single-point check of parallelism (ICH M10 § 7.2). When the 1:20 sample was inconsistent with the 1:2 sample (relative error exceeded 30%; ICH M10 § 7.2) this was evidence of violation of parallelism and the measurement was rejected (2/84 participants). Otherwise, the 1:2 measurement was accepted as > ULOQ. We did not use the 1:20 concentration estimate as this dilution factor was not validated by the manufacturer and our dilution check could not fully establish parallelism. Furthermore, measurements of AG and UAG were rejected if both species were undetectable at every timepoint, which also suggested an incompatible matrix (1/84 participants). Because failure to inhibit deacylation is a common failure mode in AG ELISAs (Blatnik & Soderstrom, 2011), we rejected AG measurements for participants with undetectable AG but detectable UAG at every timepoint (3/84 participants). No imbalance in participant exclusion rates between groups was detected (AG: Control 0/20 participants, PD 3/20, PDD 1/11, DLB 0/17, AD 2/16, *p* = 0.243 via χ^2^ test; Suppl. Table 2). Due to resource constraints, we could not test suspected samples for the presence of heterophile antibodies, we could not conduct full dilution series to establish parallelism, and we could not reassay rejected samples except where noted.

Statistical analyses were conducted to establish whether measured quantities differed relatively between condition groups across the measured timepoints. The prespecified primary and secondary endpoints were measurements of the AG:UAG ratio, and the prespecified exploratory endpoints were the plasma concentrations for the metabolic biomarkers AG, UAG, Insulin, and LEAP2. We used a linear model on log-transformed data without assuming homogeneity of variance and with censoring at the limits of quantification, used splines for age and BMI adjustment, and accounted for repeated measures within participants (as a random effect would in a mixed effects model). Specifically, for each analysis, an R *survreg* model was fit with the following parameters: the Gaussian model family, a cluster-robust sandwich variance on the *Participant* variable, and the formula *Surv(Upper, Lower, type = “interval2”) ∼ Condition + Timepoint + Condition:Timepoint + rms::rcs(Age, 3) + Sex + rms::rcs(BMI, 3) + strata(Condition, Timepoint),* where *Surv(…)* encodes a log_2_-scale ratio or concentration with appropriately calculated upper or lower censoring bounds reflecting the LLOQ and ULOQ of the underlying ELISA assays, and where *rms::rcs(…, 3)* is a restricted cubic spline (Groenwold et al., 2013), and where the *strata(…)* term allows residual variance to be modelled for each combination of disease group and prandial timepoint. In pooled analyses an additional term, *Study*, was included as both a fixed effect and within the *strata(…)* term to adjust for the batch effect between the two studies. To establish whether the *Condition:Timepoint* interaction term was significant (*p* < 0.05), i.e. whether we detected evidence of condition-specific dynamics for the analyte, an omnibus Wald test (3 d.f.) was conducted via the *car::linearHypothesis* function. When insufficient evidence of interaction was found, the interaction term was dropped and statistical analysis proceeded with the reduced model. As the AG:LEAP2 ratio has been found to be an informative biomarker of cognitive performance, we conducted unplanned post hoc statistical analyses of the AG:LEAP2, which followed the same *survreg* method.

We investigated associations between AG:UAG ratio and patient characteristics. For sex, the full model was used as described; for age and BMI, the spline term was replaced with a linear term; for MoCA, MDS-UPDRS-III, LEDD, duration of PD, and duration of dementia, the term was added to the statistical model. The slope and *p*-value of each term were extracted from the model summary, and the partial *r* was calculated from the likelihood ratio statistic comparing the full model with a reduced model from which the term was dropped. Partial residual plots to visualise these correlations were generated with *visreg*.

As an exploratory analysis, a classifier was fit to predict PD vs. PDD diagnosis from the fasted timepoint AG and UAG log_2_-scale concentrations. Censored values were imputed at LLOQ ÷ √2 and ULOQ × √2. The classification algorithm used was regularized discriminant analysis with equal priors via the *caret::train* framework. Balanced accuracy and the AUROC metric of discriminative power were calculated by leave-one-out cross-validation. Balanced accuracy was tested against random chance (1/*k*) with a one-sided Wald *z*-test based on a binomial model of class recalls, and the AUROC metric with a one-sided Mann-Whitney *U* test. A similar method was then applied to a multinomial classification also including DLB, but in this analysis, AG and UAG measurements at all timepoints were included and a logarithmic opinion pool was used to generate the final classification for each participant, with statistics then calculated by leave-one-participant-out cross-validation.

Reporting has been undertaken in accordance with the STROBE and STROBE-ME checklists for observational studies (von Elm et al., 2007; Gallo et al., 2011). We interpreted *p*-values as continuous measurements of strength of evidence (Sterne & Davey Smith, 2001).

## Data Availability

All data produced in the present study are available upon reasonable request to the authors

## Acknowledgements

We are grateful to all donors who participated. We acknowledge the Joint Clinical Research Facility, ILS, Swansea University for their support with the clinical study. This work was supported by grants from the Hilary & Galen Weston Foundation (grant no. UB190138), BRACE, the Alzheimer’s Charity (grant no. BR2286), Coleg Cymraeg Cenedlaethol (grant no. YSG22/02), Medical Research Council (MR/Y503435/1) and Race Against Dementia to JSD. PCD is supported by the Medical Research Council (grant no. MR/W000229/1). PCD and AJY are supported by the NIHR Biomedical Research Centre: Newcastle, awarded to the Newcastle upon Tyne Hospitals NHS Foundation Trust, Newcastle University, and Cumbria, Northumberland, Tyne and Wear Foundation Trust.

---

**Supplementary Table 1.**
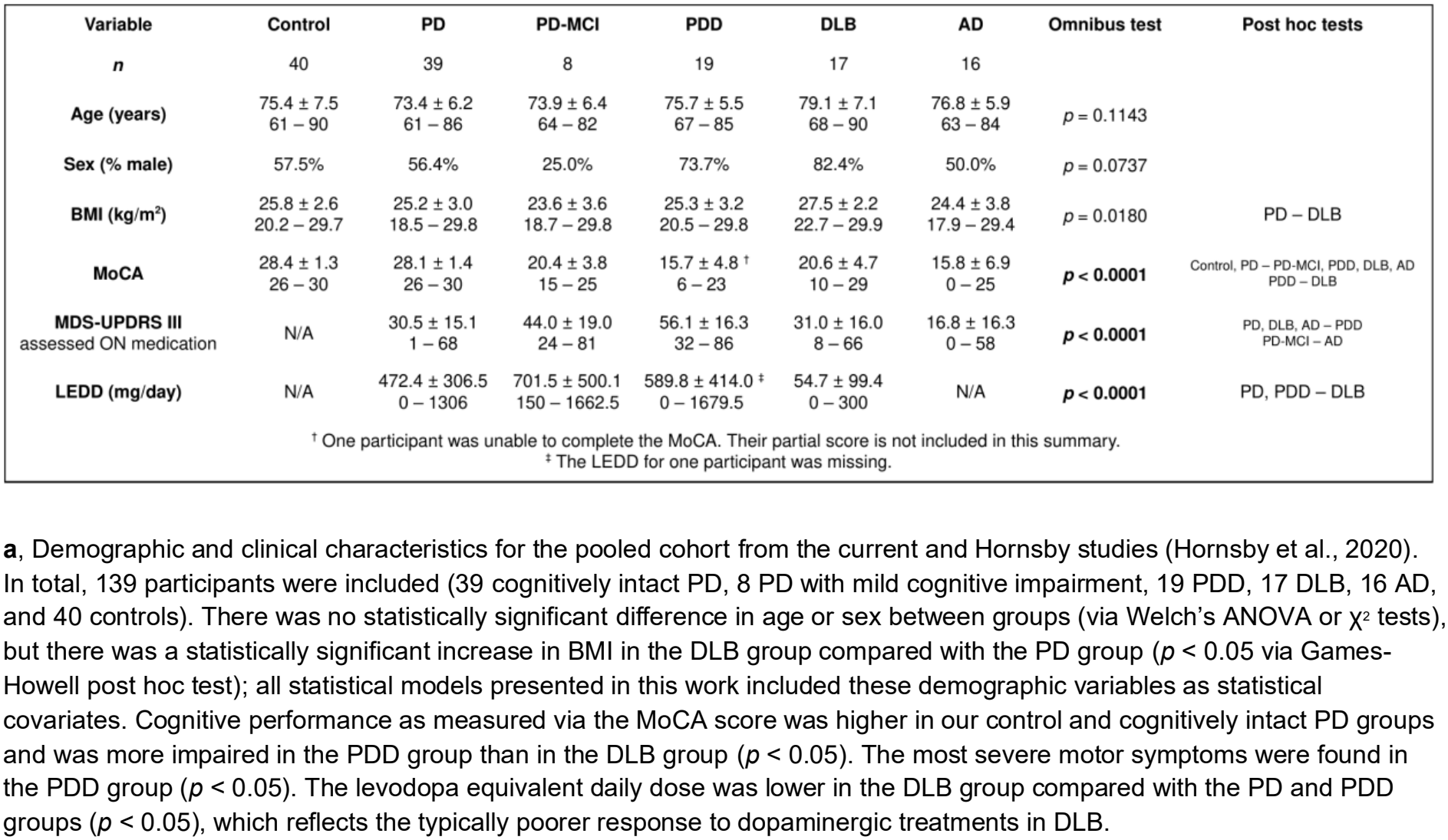

| **Variable** | **Control** | **PD** | **PD-MCI** | **PDD** | **DLB** | **AD** | **Omnibus test** | **Post hoc tests** |
|---|---|---|---|---|---|---|---|---|
| ***n*** | 40 | 39 | 8 | 19 | 17 | 16 |  |  |
| **Age (years)** | 75.4 ± 7.5<br>61 – 90 | 73.4 ± 6.2<br>61 – 86 | 73.9 ± 6.4<br>64 – 82 | 75.7 ± 5.5<br>67 – 85 | 79.1 ± 7.1<br>68 – 90 | 76.8 ± 5.9<br>63 – 84 | *p* = 0.1143 |  |
| **Sex (% male)** | 57.5% | 56.4% | 25.0% | 73.7% | 82.4% | 50.0% | *p* = 0.0737 |  |
| **BMI (kg/m<sup>2</sup>)** | 25.8 ± 2.6<br>20.2 – 29.7 | 25.2 ± 3.0<br>18.5 – 29.8 | 23.6 ± 3.6<br>18.7 – 29.8 | 25.3 ± 3.2<br>20.5 – 29.8 | 27.5 ± 2.2<br>22.7 – 29.9 | 24.4 ± 3.8<br>17.9 – 29.4 | *p* = 0.0180 | PD – DLB |
| **MoCA** | 28.4 ± 1.3<br>26 – 30 | 28.1 ± 1.4<br>26 – 30 | 20.4 ± 3.8<br>15 – 25 | 15.7 ± 4.8<sup>†</sup><br>6 – 23 | 20.6 ± 4.7<br>10 – 29 | 15.8 ± 6.9<br>0 – 25 | ***p* < 0.0001** | Control, PD – PD-MCI, PDD, DLB, AD<br>PDD – DLB |
| **MDS-UPDRS III**<br>assessed ON medication | N/A | 30.5 ± 15.1<br>1 – 68 | 44.0 ± 19.0<br>24 – 81 | 56.1 ± 16.3<br>32 – 86 | 31.0 ± 16.0<br>8 – 66 | 16.8 ± 16.3<br>0 – 58 | ***p* < 0.0001** | PD, DLB, AD – PDD<br>PD-MCI – AD |
| **LEDD (mg/day)** | N/A | 472.4 ± 306.5<br>0 – 1306 | 701.5 ± 500.1<br>150 – 1662.5 | 589.8 ± 414.0<sup>‡</sup><br>0 – 1679.5 | 54.7 ± 99.4<br>0 – 300 | N/A | ***p* < 0.0001** | PD, PDD – DLB |

<sup>†</sup> One participant was unable to complete the MoCA. Their partial score is not included in this summary.
<sup>‡</sup> The LEDD for one participant was missing.
**a**, Demographic and clinical characteristics for the pooled cohort from the current and Hornsby studies (Hornsby et al., 2020). In total, 139 participants were included (39 cognitively intact PD, 8 PD with mild cognitive impairment, 19 PDD, 17 DLB, 16 AD, and 40 controls). There was no statistically significant difference in age or sex between groups (via Welch’s ANOVA or χ<sup>2</sup> tests), but there was a statistically significant increase in BMI in the DLB group compared with the PD group (*p* < 0.05 via Games-Howell post hoc test); all statistical models presented in this work included these demographic variables as statistical covariates. Cognitive performance as measured via the MoCA score was higher in our control and cognitively intact PD groups and was more impaired in the PDD group than in the DLB group (*p* < 0.05). The most severe motor symptoms were found in the PDD group (*p* < 0.05). The levodopa equivalent daily dose was lower in the DLB group compared with the PD and PDD groups (*p* < 0.05), which reflects the typically poorer response to dopaminergic treatments in DLB.

**Supplementary Table 2.**

| **Analyte** | **Control /20** | **PD /20** | **PDD /11** | **DLB /17** | **AD /16** | **Omnibus test** |
|---|---|---|---|---|---|---|
| **AG** | 0 | 3 | 1 | 0 | 2 | *p* = 0.243 |
| **UAG** | 0 | 1 | 0 | 0 | 0 | *p* = 0.519 |
| **Insulin** | 0 | 0 | 0 | 0 | 1 | *p* = 0.367 |
| **LEAP2** | 0 | 0 | 0 | 1 | 1 | *p* = 0.530 |
| **Incomplete participants** (missing at least one timepoint, but not all timepoints) |  |  |  |  |  |  |
| **Analyte** | **Control /20** | **PD /20** | **PDD /11** | **DLB /17** | **AD /16** | **Omnibus test** |
| **AG** | 0 | 0 | 0 | 0 | 0 | *p* = 1 |
| **UAG** | 0 | 0 | 0 | 0 | 0 | *p* = 1 |
| **Insulin** | 0 | 0 | 1 | 0 | 0 | *p* = 0.152 |
| **LEAP2** | 0 | 4 | 1 | 1 | 1 | *p* = 0.230 |

Participant exclusion rates for each set of ELISA measurements. *Upper:* A total of 6 participants were excluded from the primary or secondary endpoints due to the difficulty of measuring AG in plasma. Of these, 3 participants were excluded due to inability to detect AG at any timepoint, presumably due to failure to inhibit serine esterases with AEBSF at time of collection; 1 participant was excluded due to inability to detect either AG or UAG at any timepoint; and 2 participants were excluded due to measurements that were found to violate a check of parallelism, indicating incompatibility between the matrix and the ELISA. We found no evidence for any discrepancy in exclusion rates between groups. *Lower:* For our primary and secondary endpoints, samples rejected due to excessive disagreement between duplicates were reassayed, and so all included participants had complete data; for the sets of insulin and LEAP2 ELISA measurements associated with our exploratory endpoint, we could not reassay samples rejected for this reason and some participants therefore had incomplete data.

**Supplementary Figure 1.**
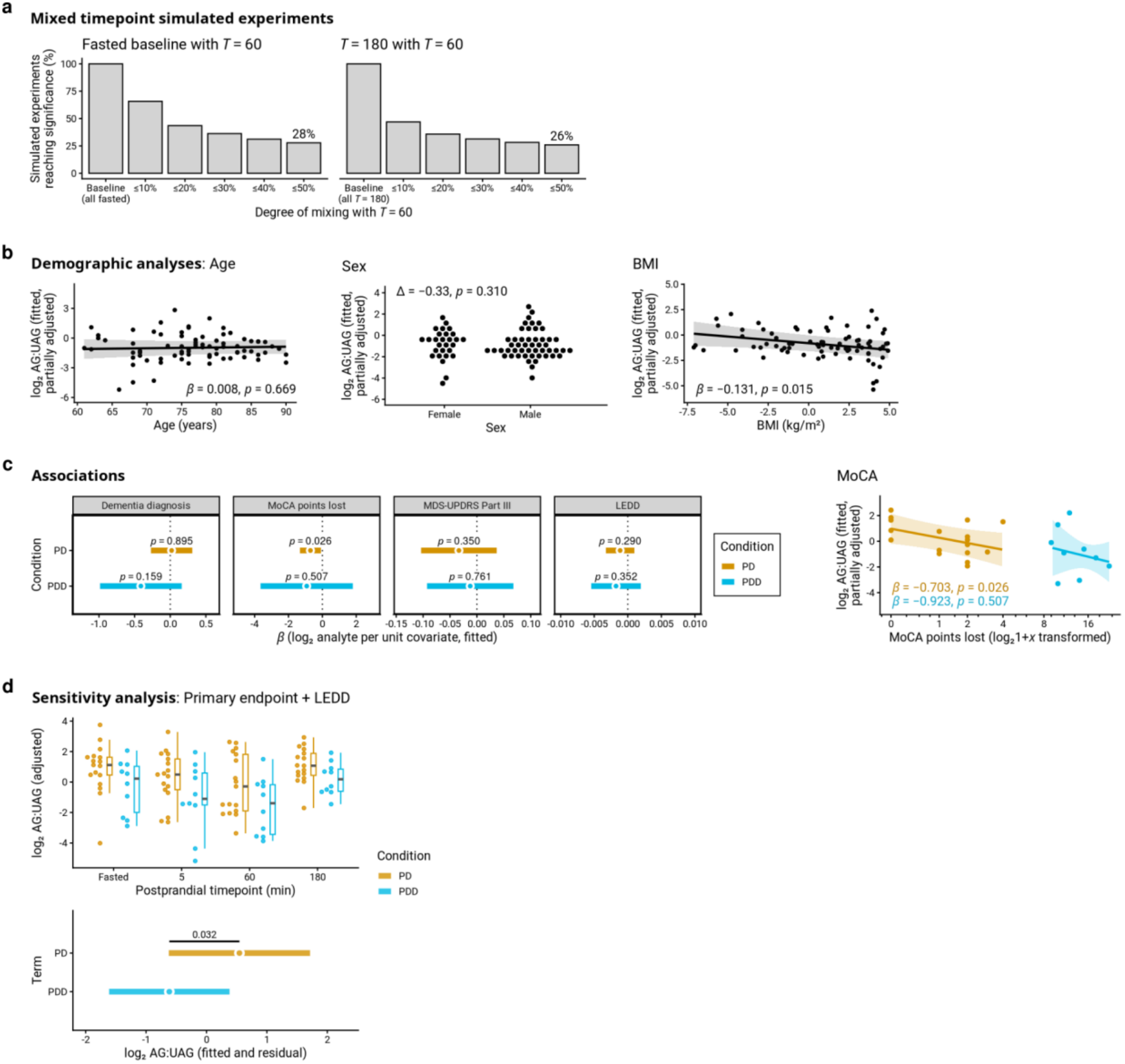
**a**, The statistical significance of the primary outcome, comparing PD and PDD, when varying degrees of timepoint mixing are simulated. *Left:* When comparing the AG:UAG ratio measured while fasting, the contrast is significant (*p* < 0.05), as described in the main text and in Fig. 1. However, as an increasing number of fasted measurements are randomly swapped for measurements taken for the same participant at 60 min postprandially, the relative statistical power (proportion of simulated experiments that reach statistical significance) decreases to 28%. *Right:* Similarly, when measurements are matched at the 180 min postprandial timepoint a significant difference is detected between PD and PDD, but increasing random swapping of measurements with those instead taken for the same participant at 60 min postprandially results in a decrease of relative statistical power to 26%. **b**, Partial residual plots showing AG:UAG ratio with age, sex, and BMI. We find moderate evidence associating each additional 5 kg/m^2^ of BMI with a −37% change in AG:UAG ratio (−56% to −8%, *p* = 0.015). **c**, Associations between AG:UAG ratio and clinical characteristics. In the partial residual plot we highlight the associations between higher AG:UAG ratio and better cognitive performance separately within the PD and PDD groups, with moderate evidence in this dataset that the association holds in PD only (−39% per doubling of MoCA points lost, −60% to −6%, *p* = 0.026) but little evidence to support an association in PDD only (*p* = 0.507). **d**, A sensitivity analysis for the primary endpoint motivated by the known constipating effect of dopaminergic medication, which includes LEDD in the statistical model as a covariate and finds the difference in AG:UAG ratio between PD and PDD remains significant (*p* = 0.032). In the extended analysis above, we found evidence for an association between AG:UAG ratio and cognitive performance within the PD group (−38.6% per doubling of points lost, −60% to −6%, *p* = 0.026), but the data were inconclusive within the PDD group (p = 0.507) (Suppl. Fig. 1c).

**Supplementary Figure 2.**
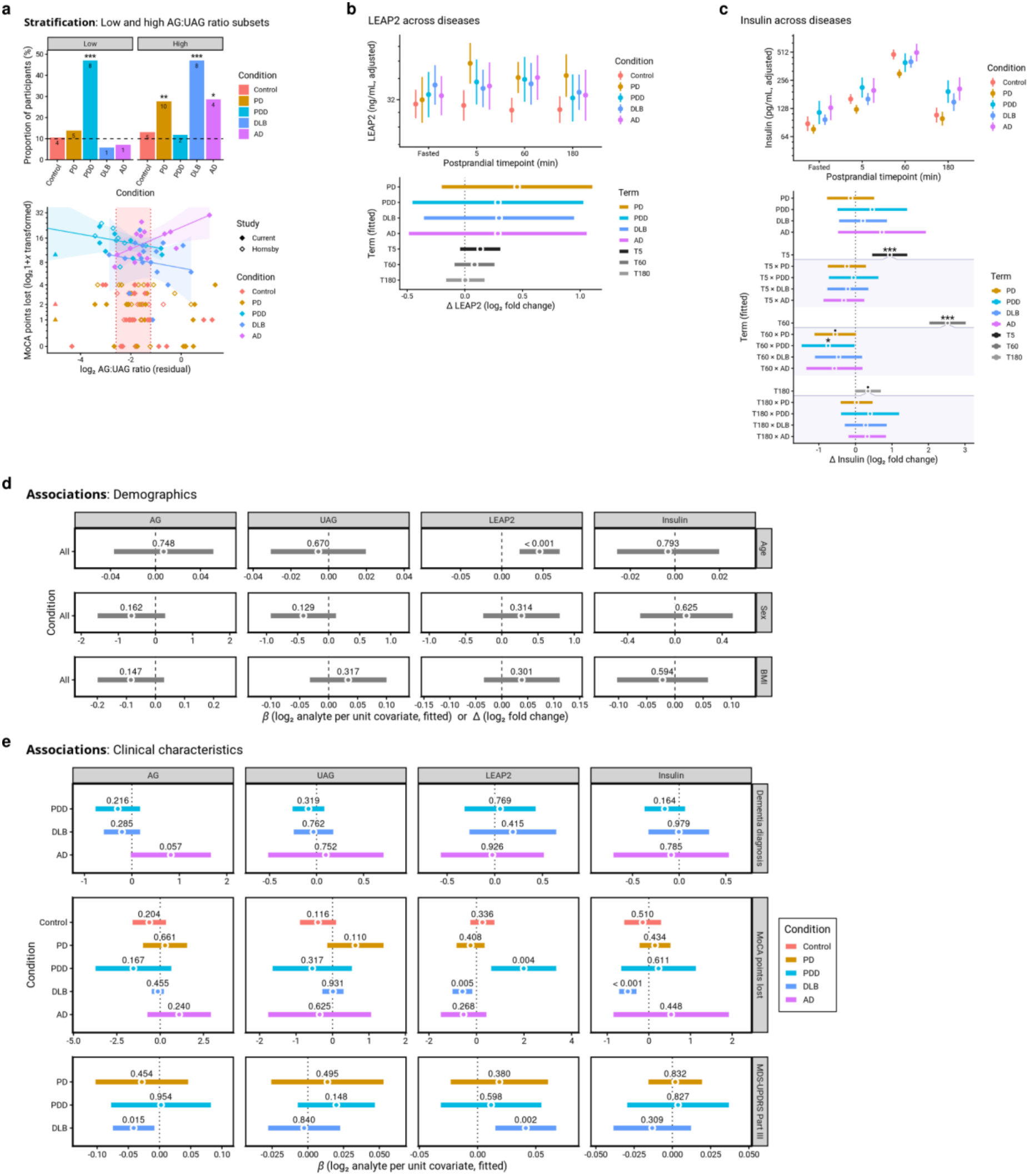
**a**, We stratified the circulating AG:UAG ratio in PD, PDD, DLB, AD, and age- and sex-matched healthy controls. We defined low, normal (not shown), and high AG:UAG subsets based on a robust estimate of the 80% prediction interval for the control group (red zone, lower plot). We found that PDD was overrepresented in the low AG:UAG subset (*p* < 0.001 via binomial test) while DLB and AD were overrepresented in the high AG:UAG subset (*p* < 0.001 DLB, *p* = 0.044 AD). We note that there are subpopulations of controls and PD in both subsets (“PDD-like” and “DLB/AD-like”), and that the PD group is also statistically overrepresented in the high AG:UAG subset (*p* = 0.002). In both PDD and DLB, higher AG:UAG broadly correlates with better cognitive performance (quantile regression), whereas in AD, higher AG:UAG broadly correlates with worse cognitive impairment (quantile regression). Analysis with a statistical model (see main text) showed that the evidence for the association was strong in AD but inconclusive in PDD and DLB (Fig. 2b, Suppl. Fig. 1c). **b**, Comparison of plasma LEAP2 between PD (*n* = 20), PDD (*n* = 11), DLB (*n* = 16), AD (*n* = 15), and age- and sex-matched healthy controls (*n* = 20). We could not conclusively resolve any difference between groups, though the data suggest a broad pattern of slight elevation in LEAP2 in all disease groups. **c**, Comparison of plasma insulin between PD (*n* = 20), PDD (*n* = 11), DLB (*n* = 17), AD (*n* = 15), and age- and sex-matched healthy controls (*n* = 20). Group-specific postprandial dynamics were detected (*p* = 0.031 via omnibus test of interaction terms) so a full model including interaction terms with prandial timepoint was analysed. We found weak evidence in support of a shallow peak at 60 min following feeding in PD (*p* < 0.1) and moderate evidence for a shallow peak in PDD (*p* < 0.05). We could not conclusively resolve a complete set of dynamic differences between disease groups, but the data are broadly consistent with a pattern of insulin resistance across participants with dementia. **d**, Associations between circulating concentrations of metabolic hormones and demographic variables. Notably, we found strong evidence that LEAP2 increases with age across the cohort (37% per additional decade, 16% to 63%, *p* < 0.001). **e**, Associations between circulating concentrations of metabolic hormones and clinical characteristics. In the extended analysis above, DLB participants with higher circulating concentration of LEAP2 had better cognitive performance (−34% per doubling of MoCA points lost, −50% to −11%, *p* = 0.005) but, conversely, more severe motor symptoms (33.3% per 10 points of MDS-UPDRS Part III score, 11.2% to 59.8%, *p* = 0.002) (Suppl. Fig. 2e).

**Supplementary Figure 3.**
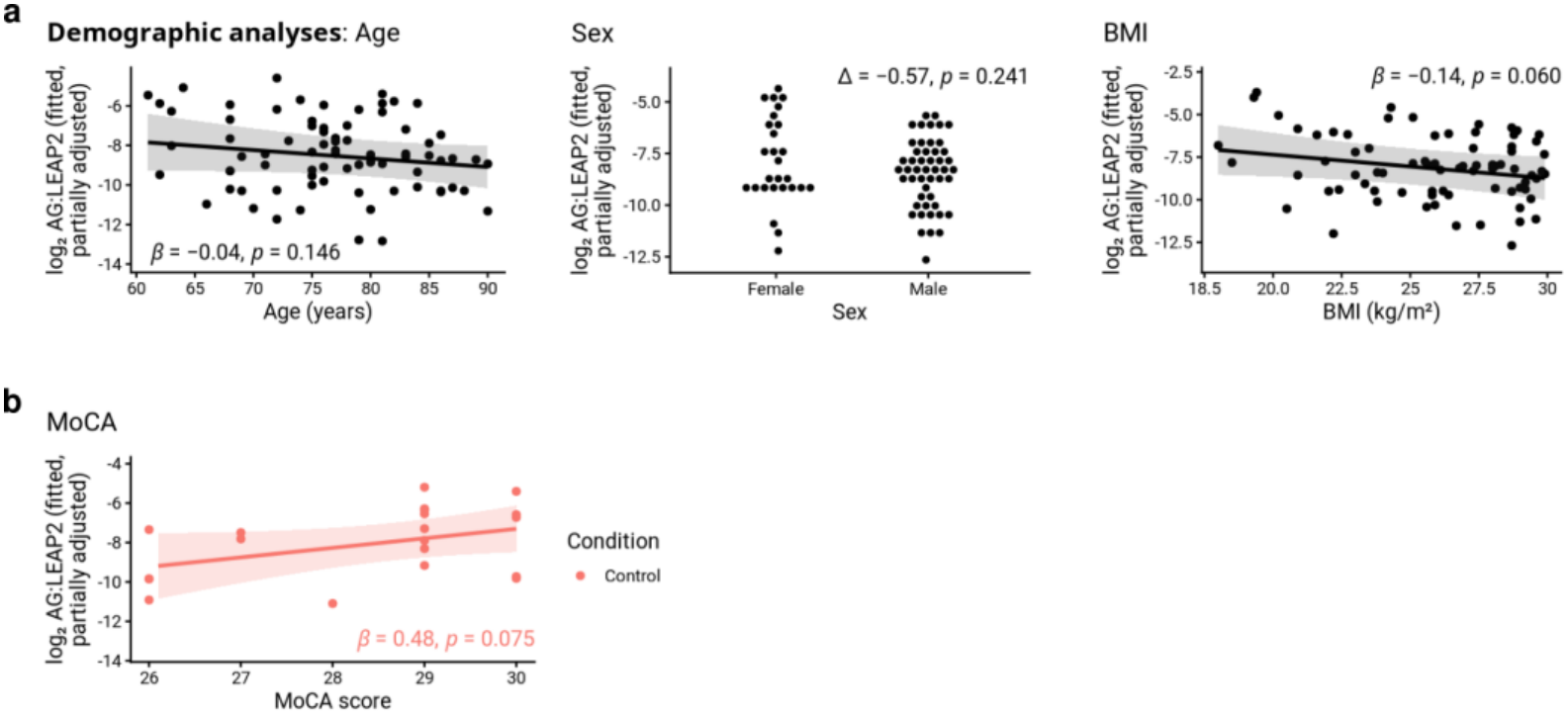
**a**, Demographic analyses for the AG:LEAP2 ratio found weak evidence for inverse associations with participant age (−26% per additional decade, −50% to 11%, *p* = 0.146) and BMI (−38% per additional 5 kg/m², −63% to 2%, *p* = 0.060). **b**, A partial residual plot showing a positive association between higher AG:LEAP2 ratio and better cognitive performance as measured via the MoCA score (40% per additional point of MoCA score, −3% to 102%, *p* = 0.075), which is consistent with the results in a previous study (Tian et al., 2023a).

**Supplementary Figure 4.**
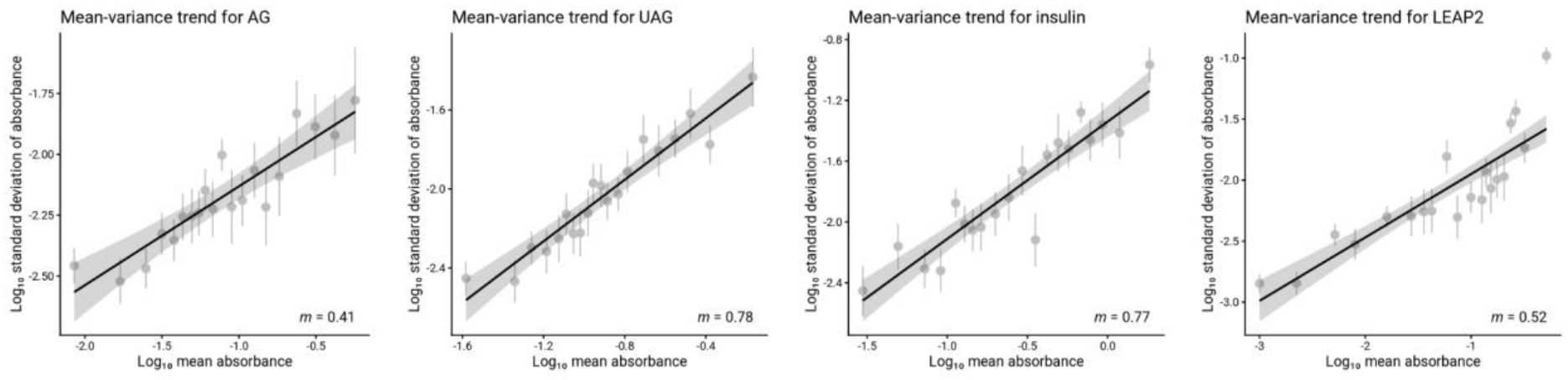
Mean-variance trends for each ELISA dataset. These trends estimate power laws for the expected variance in measurements at varying absorbances (AG *x*^0.82^, UAG *x*^1.56^, Insulin *x*^1.54^, LEAP2 *x*^1.02^), which establish whether 1/*y* or 1/*y*^2^ weighting is more optimal for standard curve fitting via weighted least squares. Because these trends were less than *x*^2^, we chose 1/*y* weighting.

## References

1. van Dyck, C. H. et al. Lecanemab in Early Alzheimer’s Disease. N Engl J Med 388, 9–21 (2023). 10.1056/NEJMoa2212948

2. Palmqvist, S. et al. Discriminative Accuracy of Plasma Phospho-tau217 for Alzheimer Disease vs Other Neurodegenerative Disorders. JAMA 324, 772–781 (2020). 10.1001/jama.2020.12134

3. Gouveia, H. J. C. B., dos Santos-Júnior, O. H. & Frasnelli, J. Fasting and postprandial Ghrelin levels in Parkinson’s disease: a systematic review and meta-analysis. NPJ Parkinsons Dis 11, 212 (2025). 10.1038/s41531-025-01066-0

4. Hornsby, A. K. E. et al. Unacylated-Ghrelin Impairs Hippocampal Neurogenesis and Memory in Mice and Is Altered in Parkinson’s Dementia in Humans. Cell Rep Med 1, 100120 (2020). 10.1016/j.xcrm.2020.100120

5. Borghammer, P. et al. Neuropathological evidence of body-first vs. brain-first Lewy body disease. Neurobiol Dis 161, 105557 (2021). 10.1016/j.nbd.2021.105557

6. Borghammer, P. et al. A postmortem study suggests a revision of the dual-hit hypothesis of Parkinson’s disease. NPJ Parkinsons Dis 8, 166 (2022). 10.1038/s41531-022-00436-2

7. Desplats, P. et al. Inclusion formation and neuronal cell death through neuron-to-neuron transmission of α-synuclein. Proc Natl Acad Sci U S A 106, 13010–13015 (2009). 10.1073/pnas.0903691106

8. Kim, S. et al. Transneuronal Propagation of Pathologic α-Synuclein from the Gut to the Brain Models Parkinson’s Disease. Neuron 103, 627–641.e7 (2019). 10.1016/j.neuron.2019.05.035

9. Van Den Berge, N., et al. Evidence for bidirectional and trans-synaptic parasympathetic and sympathetic propagation of alpha-synuclein in rats. Acta Neuropathol 138, 535–550 (2019). 10.1007/s00401-019-02040-w

10. Andersen, K. B. et al. Sympathetic and parasympathetic subtypes of body-first Lewy body disease observed in postmortem tissue from prediagnostic individuals. Nat Neurosci 28, 925–936 (2025). 10.1038/s41593-025-01910-9

11. Bohórquez, D. V. et al. Neuroepithelial circuit formed by innervation of sensory enteroendocrine cells. J Clin Invest 125, 782–786 (2015). 10.1172/JCI78361

12. Chandra, R., Hiniker, A., Kuo, Y.-M., Nussbaum, R. L. & Liddle, R. A. α-Synuclein in gut endocrine cells and its implications for Parkinson’s disease. JCI Insight 2, e92295 (2017). 10.1172/jci.insight.92295

13. Chandra, R. et al. Gut mucosal cells transfer α-synuclein to the vagus nerve. JCI Insight 8, e172192 (2023). 10.1172/jci.insight.172192

14. Osawa, H. et al. Impaired Production of Gastric Ghrelin in Chronic Gastritis Associated with *Helicobacter pylori*. J Clin Endocrinol Metab 90, 10–16 (2005). 10.1210/jc.2004-1330

15. Williams, D. L., Grill, H. J., Cummings, D. E. & Kaplan, J. M. Vagotomy Dissociates Short- and Long-Term Controls of Circulating Ghrelin. Endocrinology 144, 5184–5187 (2003). 10.1210/en.2003-1059

16. Postuma, R. B. et al. Rapid eye movement sleep behavior disorder and risk of dementia in Parkinson’s disease: A prospective study. Mov Disord 27, 720–726 (2012). 10.1002/mds.24939

17. Anang, J. B. M. et al. Dementia Predictors in Parkinson Disease: A Validation Study. J Parkinsons Dis 7, 159–162 (2017). 10.3233/JPD-160925

18. Borghammer, P., Okkels, N. & Weintraub, D. Parkinson’s Disease and Dementia with Lewy Bodies: One and the Same. J Parkinsons Dis 14, 383–397 (2024). 10.3233/JPD-240002

19. Knudsen, K. et al. Gastrointestinal Transit Time in Parkinson’s Disease Using a Magnetic Tracking System. J Parkinsons Dis 7, 471–479 (2017). 10.3233/JPD-171131

20. Camacho, M. et al. Early constipation predicts faster dementia onset in Parkinson’s disease. NPJ Parkinsons Dis 7, 45 (2021). 10.1038/s41531-021-00191-w

21. Masuda, Y. et al. Ghrelin Stimulates Gastric Acid Secretion and Motility in Rats. Biochem Biophys Res Commun 276, 905–908 (2000). 10.1006/bbrc.2000.3568

22. Edholm, T., Levin, F., Hellström, P. M. & Schmidt, P. T. Ghrelin stimulates motility in the small intestine of rats through intrinsic cholinergic neurons. Regul Pept 121, 25–30 (2004). 10.1016/j.regpep.2004.04.001

23. Shimizu, Y. et al. Evidence that stimulation of ghrelin receptors in the spinal cord initiates propulsive activity in the colon of the rat. J Physiol 576, 329–338 (2006). 10.1113/jphysiol.2006.116160

24. Furness, J. B. et al. Dopamine and ghrelin receptor co-expression and interaction in the spinal defecation centers. Neurogastroenterol Motil 33, e14051 (2021). 10.1111/nmo.14051

25. Anderson, K. A. et al. Hypothalamic CaMKK2 Contributes to the Regulation of Energy Balance. Cell Metab 7, 377–388 (2008). 10.1016/j.cmet.2008.02.011

26. Navarro, G. et al. A Significant Role of the Truncated Ghrelin Receptor GHS-R1b in Ghrelin-induced Signaling in Neurons. J Biol Chem 291, 13048–13062 (2016). 10.1074/jbc.M116.715144

27. Cuellar, J. N. & Isokawa, M. Ghrelin-induced activation of cAMP signal transduction and its negative regulation by endocannabinoids in the hippocampus. Neuropharmacology 60, 842–851 (2011). 10.1016/j.neuropharm.2010.12.024

28. M’Kadmi, C., et al. Agonism, Antagonism, and Inverse Agonism Bias at the Ghrelin Receptor Signaling. J Biol Chem 290, 27021–27039 (2015). 10.1074/jbc.M115.659250

29. Garbett, K. et al. Synaptic Gα12/13 signaling establishes hippocampal PV inhibitory circuits. Proc Natl Acad Sci U S A 121, e2407828121 (2024). 10.1073/pnas.2407828121

30. Bouzo-Lorenzo, M. et al. Distinct phosphorylation sites on the ghrelin receptor, GHSR1a, establish a code that determines the functions of β-arrestins. Sci Rep 6, 22495 (2016). 10.1038/srep22495

31. Damian, M. et al. High Constitutive Activity Is an Intrinsic Feature of Ghrelin Receptor Protein: A Study with a Functional Monomeric GHS-R1a Receptor Reconstituted in Lipid Discs. J Biol Chem 287, 3630–3641 (2012). 10.1074/jbc.M111.288324

32. Camiña, J. P. et al. Desensitization and Endocytosis Mechanisms of Ghrelin-Activated Growth Hormone Secretagogue Receptor 1a. Endocrinology 145, 930–940 (2004). 10.1210/en.2003-0974

33. Holst, B., Cygankiewicz, A., Jensen, T. H., Ankersen, M. & Schwartz, T. W. High Constitutive Signaling of the Ghrelin Receptor—Identification of a Potent Inverse Agonist. Mol Endocrinol 17, 2201–2210 (2003). 10.1210/me.2003-0069

34. M’Kadmi, C. et al. N-Terminal Liver-Expressed Antimicrobial Peptide 2 (LEAP2) Region Exhibits Inverse Agonist Activity toward the Ghrelin Receptor. J Med Chem 62, 965–973 (2019). 10.1021/acs.jmedchem.8b01644

35. Toshinai, K. et al. Des-Acyl Ghrelin Induces Food Intake by a Mechanism Independent of the Growth Hormone Secretagogue Receptor. Endocrinology 147, 2306–2314 (2006). 10.1210/en.2005-1357

36. Hornsby, A. K. E. et al. Short-term calorie restriction enhances adult hippocampal neurogenesis and remote fear memory in a Ghsr-dependent manner. Psychoneuroendocrinology 63, 198–207 (2016). 10.1016/j.psyneuen.2015.09.023

37. Kent, B. A. et al. The orexigenic hormone acyl-ghrelin increases adult hippocampal neurogenesis and enhances pattern separation. Psychoneuroendocrinology 51, 431–439 (2015). 10.1016/j.psyneuen.2014.10.015

38. Kern, A. et al. Hippocampal Dopamine/DRD1 Signaling Dependent on the Ghrelin Receptor. Cell 163, 1176–1190 (2015). 10.1016/j.cell.2015.10.062

39. Li, N. et al. Selectively increasing GHS-R1a expression in dCA1 excitatory/inhibitory neurons have opposite effects on memory encoding. Mol Brain 14, 157 (2021). 10.1186/s13041-021-00866-8

40. Zhang, M. et al. Increased GHS-R1a expression in the hippocampus impairs memory encoding and contributes to AD-associated memory deficits. Commun Biol 7, 1334 (2024). 10.1038/s42003-024-06914-y

41. Tang, T. et al. Quinpirole ameliorates nigral dopaminergic neuron damage in Parkinson’s disease mouse model through activating GHS-R1a/D2R heterodimers. Acta Pharmacol Sin 44, 1564–1575 (2023). 10.1038/s41401-023-01063-0

42. Suda, Y. et al. Down-regulation of ghrelin receptors on dopaminergic neurons in the substantia nigra contributes to Parkinson’s disease-like motor dysfunction. Mol Brain 11, 6 (2018). 10.1186/s13041-018-0349-8

43. Rees, D. et al. Acyl-Ghrelin Attenuates Neurochemical and Motor Deficits in the 6-OHDA Model of Parkinson’s Disease. Cell Mol Neurobiol 43, 2377–2384 (2023). 10.1007/s10571-022-01282-9

44. Bayliss, J. A. et al. Acylated but not des-acyl ghrelin is neuroprotective in an MPTP mouse model of Parkinson’s disease. J Neurochem 137, 460–471 (2016). 10.1111/jnc.13576

45. Andrews, Z. B. et al. Ghrelin Promotes and Protects Nigrostriatal Dopamine Function via a UCP2-Dependent Mitochondrial Mechanism. J Neurosci 29, 14057–14065 (2009). 10.1523/JNEUROSCI.3890-09.2009

46. Bayliss, J. A. et al. Ghrelin-AMPK Signaling Mediates the Neuroprotective Effects of Calorie Restriction in Parkinson’s Disease. J Neurosci 36, 3049–3063 (2016). 10.1523/JNEUROSCI.4373-15.2016

47. He, X., Yuan, W., Liu, F., Feng, J. & Guo, Y. Acylated Ghrelin is Protective Against 6-OHDA-induced Neurotoxicity by Regulating Autophagic Flux. Front Pharmacol 11, 586302 (2021). 10.3389/fphar.2020.586302

48. Xiao, X. et al. GHSR deficiency exacerbates Parkinson’s disease pathology by impairing autophagy. Redox Biol 76, 103322 (2024). 10.1016/j.redox.2024.103322

49. Wang, H. et al. Ghrelin protects dopaminergic neurons against MPTP neurotoxicity through promoting autophagy and inhibiting endoplasmic reticulum mediated apoptosis. Brain Res 1746, 147023 (2020). 10.1016/j.brainres.2020.147023

50. Song, N. et al. Assessments of plasma ghrelin levels in the early stages of Parkinson’s disease. Mov Disord 32, 1487–1491 (2017). 10.1002/mds.27095

51. Woolley, J. D. et al. Satiety-related hormonal dysregulation in behavioral variant frontotemporal dementia. Neurology 82, 512–520 (2014). 10.1212/WNL.0000000000000106

52. Sulzer, D. et al. T cells from patients with Parkinson’s disease recognize α-synuclein peptides. Nature 546, 656–661 (2017). 10.1038/nature22815

53. De Schepper, S. et al. Intestinal macrophages modulate synucleinopathy along the gut–brain axis. Nature 651, 174–184 (2026). 10.1038/s41586-025-09984-y

54. Williams, G. P. et al. CD4 T cells mediate brain inflammation and neurodegeneration in a mouse model of Parkinson’s disease. Brain 144, 2047–2059 (2021). 10.1093/brain/awab103

55. Moon, J.-S. et al. Cytotoxic T cell recognition of α-synuclein drives pathogenic immune responses in multiple system atrophy. Proc Natl Acad Sci U S A 123, e2537271123 (2026). 10.1073/pnas.2537271123

56. Waseem, T., Duxbury, M., Ito, H., Ashley, S. W. & Robinson, M. K. Exogenous ghrelin modulates release of pro-inflammatory and anti-inflammatory cytokines in LPS-stimulated macrophages through distinct signaling pathways. Surgery 143, 334–342 (2008). 10.1016/j.surg.2007.09.039

57. Dixit, V. D. et al. Ghrelin inhibits leptin- and activation-induced proinflammatory cytokine expression by human monocytes and T cells. J Clin Invest 114, 57–66 (2004). 10.1172/JCI21134

58. Xu, Y. et al. Ghrelin Inhibits the Differentiation of T Helper 17 Cells through mTOR/STAT3 Signaling Pathway. PLoS One 10, e0117081 (2015). 10.1371/journal.pone.0117081

59. Dixit, V. D. et al. Reduction of T cell–derived ghrelin enhances proinflammatory cytokine expression: implications for age-associated increases in inflammation. Blood 113, 5202–5205 (2009). 10.1182/blood-2008-09-181255

60. Noh, J. Y. et al. The expression and function of growth hormone secretagogue receptor in immune cells: A current perspective. Exp Biol Med (Maywood) 247, 2184–2191 (2022). 10.1177/15353702221121635

61. Wu, R. et al. Orexigenic Hormone Ghrelin Attenuates Local and Remote Organ Injury after Intestinal Ischemia-Reperfusion. PLoS One 3, e2026 (2008). 10.1371/journal.pone.0002026

62. Trotta, M. C. et al. Changes in Circulating Acylated Ghrelin and Neutrophil Elastase in Diabetic Retinopathy. Medicina (Kaunas) 60, 118 (2024). 10.3390/medicina60010118

63. Williams-Gray, C. H. et al. Serum immune markers and disease progression in an incident Parkinson’s disease cohort (ICICLE-PD). Mov Disord 31, 995–1003 (2016). 10.1002/mds.26563

64. Bartl, M. et al. Blood Markers of Inflammation, Neurodegeneration, and Cardiovascular Risk in Early Parkinson’s Disease. Mov Disord 38, 68–81 (2023). 10.1002/mds.29257

65. Marques, A. et al. Glucose dysregulation in Parkinson’s disease: Too much glucose or not enough insulin? Parkinsonism Relat Disord 55, 122–127 (2018). 10.1016/j.parkreldis.2018.05.026

66. Kuusisto, J. et al. Association between features of the insulin resistance syndrome and Alzheimer’s disease independently of apolipoprotein E4 phenotype: cross sectional population based study. BMJ 315, 1045–1049 (1997). 10.1136/bmj.315.7115.1045

67. Tian, J. et al. Liver-expressed antimicrobial peptide 2 elevation contributes to age-associated cognitive decline. JCI Insight 8, e166175 (2023). 10.1172/jci.insight.166175

68. Howe, S. L. et al. Associations of postprandial ghrelin, liver-expressed antimicrobial peptide 2 and leptin levels with body composition, disease progression and survival in patients with amyotrophic lateral sclerosis. Eur J Neurol 31, e16052 (2024). 10.1111/ene.16052

69. Francisco, V. et al. Levels of the Novel Endogenous Antagonist of Ghrelin Receptor, Liver-Enriched Antimicrobial Peptide-2, in Patients with Rheumatoid Arthritis. Nutrients 12, 1006 (2020). 10.3390/nu12041006

70. Tian, J. et al. Disrupted hippocampal growth hormone secretagogue receptor 1α interaction with dopamine receptor D1 plays a role in Alzheimer’s disease. Sci Transl Med 11, eaav6278 (2019). 10.1126/scitranslmed.aav6278

71. Tian, J. et al. Elevated Ghrelin Promotes Hippocampal Ghrelin Receptor Defects in Humanized Amyloid-β Knockin Mice During Aging. J Alzheimers Dis 96, 1579–1592 (2023). 10.3233/JAD-231002

72. Yoshino, Y. et al. Ghrelin cascade changes in the peripheral blood of Japanese patients with Alzheimer’s disease. J Psychiatr Res 107, 79–85 (2018). 10.1016/j.jpsychires.2018.10.011

73. Cao, X. et al. Increased Serum Acylated Ghrelin Levels in Patients with Mild Cognitive Impairment. J Alzheimers Dis 61, 545–552 (2018). 10.3233/JAD-170721

74. Unger, M. M. et al. Postprandial ghrelin response is reduced in patients with Parkinson’s disease and idiopathic REM sleep behaviour disorder: a peripheral biomarker for early Parkinson’s disease? J Neurol 258, 982–990 (2011). 10.1007/s00415-010-5864-1

75. Petrou, M. et al. Amyloid deposition in Parkinson’s disease and cognitive impairment: A systematic review. Mov Disord 30, 928–935 (2015). 10.1002/mds.26191

76. Hepp, D. H. et al. Distribution and Load of Amyloid-β Pathology in Parkinson Disease and Dementia with Lewy Bodies. J Neuropathol Exp Neurol 75, 936–945 (2016). 10.1093/jnen/nlw070

77. Hannaway, N. et al. Neuroimaging and plasma biomarker differences and commonalities in Lewy body dementia subtypes. Alzheimers Dement 21, e70274 (2025). 10.1002/alz.70274

78. Kannarkat, G. T. et al. Blood α-Synuclein Separates Parkinson’s Disease from Dementia with Lewy Bodies. Ann Neurol 98, 682–698 (2025). 10.1002/ana.27288

79. Bellomo, G. et al. Plasma proteome profiling identified biomarkers for the differential diagnosis and molecular staging of neurodegenerative dementias. Nat Aging 6, 1717–1732 (2026). 10.1038/s43587-026-01162-7

80. Tomlinson, C. L. et al. Systematic review of levodopa dose equivalency reporting in Parkinson’s disease. Mov Disord 25, 2649–2653 (2010). 10.1002/mds.23429

81. Nasreddine, Z. S. et al. The Montreal Cognitive Assessment, MoCA: A Brief Screening Tool For Mild Cognitive Impairment. J Am Geriatr Soc 53, 695–699 (2005). 10.1111/j.1532-5415.2005.53221.x

82. Jorm, A. F. A short form of the Informant Questionnaire on Cognitive Decline in the Elderly (IQCODE): development and cross-validation. Psychol Med 24, 145–153 (1994). 10.1017/s003329170002691x

83. Goetz, C. G. et al. Movement Disorder Society-sponsored revision of the Unified Parkinson’s Disease Rating Scale (MDS-UPDRS): Scale presentation and clinimetric testing results. Mov Disord 23, 2129–2170 (2008). 10.1002/mds.22340

84. Mosimann, U. P. et al. A semi-structured interview to assess visual hallucinations in older people. Int J Geriatr Psychiatry 23, 712–718 (2008). 10.1002/gps.1965

85. Emre, M. et al. Clinical diagnostic criteria for dementia associated with Parkinson’s disease. Mov Disord 22, 1689–1707 (2007). 10.1002/mds.21507

86. McKeith, I. G. et al. Diagnosis and management of dementia with Lewy bodies: Fourth consensus report of the DLB Consortium. Neurology 89, 88–100 (2017). 10.1212/WNL.0000000000004058

87. McKhann, G. M. et al. The diagnosis of dementia due to Alzheimer’s disease: Recommendations from the National Institute on Aging-Alzheimer’s Association workgroups on diagnostic guidelines for Alzheimer’s disease. Alzheimers Dement 7, 263–269 (2011). 10.1016/j.jalz.2011.03.005

88. Lee, J. W. et al. Fit-for-Purpose Method Development and Validation for Successful Biomarker Measurement. Pharm Res 23, 312–328 (2006). 10.1007/s11095-005-9045-3

89. Blatnik, M. & Soderstrom, C. I. A practical guide for the stabilization of acylghrelin in human blood collections. Clin Endocrinol (Oxf) 74, 325–331 (2011). 10.1111/j.1365-2265.2010.03916.x

90. Groenwold, R. H. H. et al. Adjustment for continuous confounders: an example of how to prevent residual confounding. CMAJ 185, 401–406 (2013). 10.1503/cmaj.120592

91. von Elm, E., et al. The Strengthening the Reporting of Observational Studies in Epidemiology (STROBE) Statement: Guidelines for Reporting Observational Studies. PLoS Med 4, e296 (2007). 10.1371/journal.pmed.0040296

92. Gallo, V., et al. STrengthening the Reporting of OBservational studies in Epidemiology – Molecular Epidemiology (STROBE-ME): An Extension of the STROBE Statement. PLoS Med 8, e1001117 (2011). 10.1371/journal.pmed.1001117

93. Sterne, J. A. C. & Davey Smith, G. Sifting the evidence—what’s wrong with significance tests? Another comment on the role of statistical methods. BMJ 322, 226–231 (2001). 10.1136/bmj.322.7280.226

